# Sodium channel mosaicism links variant burden to cortical malformation, network dysfunction, and antisense oligonucleotide rescue

**DOI:** 10.64898/2026.12.14.26370426

**Authors:** Dan Zhao, Qiurui Chen, Ruilong Hu, Madeline C. Burke, Xin Han, Sean R. Golinski, Chen Cheng, Edward Yang, Jennifer E. Nei, Richard S. Smith

**Affiliations:** Northwestern University, Feinberg School of Medicine, Chicago, IL, 60611, USA; Division of Genetics and Genomics, and Howard Hughes Medical Institute, Boston Children’s Hospital, Boston, MA 02115, USA; Department of Radiology, Boston Children’s Hospital, Harvard Medical School, Boston, MA, USA

**Keywords:** Cortical Development, Somatic Variant, Mosaicism, Polymicrogyria (PMG), SCN3A, Nav1.3, Voltage-Gated Sodium Channel (VGSC), antisense oligonucleotide, outer radial glia, Induced pluripotent stem cell

## Abstract

Prenatal channelopathies are severe disorders caused by abnormal ion channel function in developing tissues associated with germline heterozygous variants. Here we evaluate how the variant allele fraction (VAF) of a pathogenic variant correlates with disease severity in a brain malformation (MCDs) associated gene *SCN3A.* We find that a gain-of-function ion-channel pathology in only a subset of cells may be sufficient to trigger MCDs with a spectrum of severity. We identify two unrelated individuals with the same *de novo* p.R1621Q mutation in *SCN3A,* one mosaic and one germline. The individual with a mosaic variant (∼17% VAF) presented with bilateral Perisylvian polymicrogyria (PMG). The individual with a germline variant (50% VAF) displayed bilateral diffuse PMG. Patch clamp analysis of iNeurons derived from iPSCs containing SCN3A-p.R1621Q demonstrated increased persistent sodium current and neuronal excitability, which can be partially recovered with a novel antisense oligonucleotide. *In vitro* mosaicism modeling demonstrated 12.5-25% allele fraction of variant neurons was sufficient to disrupt neural circuits. These findings link mosaicism with neuronal network dysfunction and phenotypic variability of prenatal channelopathies.

## INTRODUCTION

Mosaic (or post-zygotic) variants are increasingly identified as contributors to neurological disease, including focal epilepsy, autism spectrum disorder (ASD), schizophrenia, and other later onset diseases^1,2^. Ion channel diseases commonly present as postnatal disorders, many of which are associated with heterozygous germline variants in fully differentiated tissues^3^, yet, recent human genetics studies now link prenatally enriched ion channel dysfunction to malformations of cortical development (MCD), underscoring the crucial role of prenatal ion flux as a key factor in establishing proper neocortical architecture^4,5^. Implementation of deep sequencing approaches has enabled the identification of small variant allele fraction (VAF) of pathogenic alleles in undiagnosed patients, expanding disease heterogeneity phenotypes^6,7^.

Unlike germline variants that are present in every cell’s genome in the human body, mosaic variants arise during development and are restricted to a subset of cells, presumably of common lineages. The phenotypic severity of a mosaic variant will depend on several factors: the functional effect of the variant, the gene’s developmental expression/accessibility, and the proportion of cells carrying the variant necessary to disrupt the function of different tissues (e.g. bladder vs brain)^6,8,9^. Human genetic studies have identified germline prenatal channelopathies that disrupt cortical organization^4^, including *SCN3A* variants associated with polymicrogyria (PMG), epilepsy, developmental impairment, and prominent speech and oral-motor dysfunction^4,10,11,12^. *SCN3A* encodes the voltage-gated sodium channel Na_V_1.3, which is highly expressed during early human cortical development, including in progenitor populations of the outer subventricular zone and neurons in the cortical plate^10^. Therefore MCD-associated *SCN3A* variants gain-of-function (GoF) phenotypes seen in heterologous cell models^10,11^, likely have both cell and non-cell autonomous effects^10^. For SCN3A-associated disease, it remains unknown what fraction of cells carrying a pathogenic variant, and the associated GoF impacts, is sufficient to disrupt cortical network function and brain development.

Antisense oligonucleotides (ASOs) have emerged as promising therapeutic tools for varied diseases, including diabetes, hyperlipidemias, cardiovascular diseases, cancer, and neurogenetic disorders^13–16^. Gapmer ASOs target RNA degradation through an RNase H-dependent mechanism^17–19^, and can selectively modulate the expression of target genes. For example, the successful ASO knockdown of K_Na_1.1 in midgestational human neurons and induced neurons *in vitro*^20,21^, highlights the potential of ASO therapeutic intervention for ion channels without selective small molecule agents.

Here, we evaluated the MCD-associated ion channel gene *SCN3A* in the context of mosaic and germline variants, and their associated phenotypes. Specifically, we quantified VAFs in two unrelated individuals with the identical genetic variant p.Arg1621Gln in *SCN3A* (SCN3A-p.R1621Q), and performed *in vitro* modeling using cortical neurons differentiated from patient derived pluripotent stem cells (iPSCs). Patch clamp assessment of SCN3A-p.R1621Q variant neurons demonstrated a GoF effect, with larger persistent sodium current, and increased sensitivity to stimulus induced action potential (AP). Moreover, we generated a novel SCN3A-targeting knockdown ASO treatment to validate GoF phenotypes and therapeutic feasibility. Following 10 days of ASO treatment, the hyperexcitable phenotype of SCN3A-p.R1621Q neurons was partially rescued, with reduced AP bursting and normalized spiking properties. To examine how increasing proportions of patient-derived neurons can disrupt network population activity, we generated mixed cultures of SCN3A-p.R1621Q and control iNeurons at varying proportions, corresponding to expected VAFs ranging from 0% to 50%. *In vitro* multi-electrode array (MEA) and calcium imaging studies of mosaicism suggested that a relatively low VAF (12.5-25%) is sufficient to disrupt neural circuits. By linking VAF to human phenotype and *in vitro* models, we establish a burden of mosaic SCN3A variants disrupts developing neural networks.

## RESULTS

### Germline and mosaic SCN3A variant p.R1621Q result in brain malformations with variable severity

Here, we described two unrelated individuals with PMG that have the identical *de novo SCN3A* variant, NM_006922.4 c.4862G>A (2:165091291C>T, GRCh38) resulting in p.R1621Q. PMG is the most common MCD and is characterized by abnormal microscopic gyration and layering of the cerebral cortex^22^. PMG has recently been associated with pathogenic ion channels variants^23^, including the developmentally enriched voltage-gated sodium channel (VGSC) alpha subunit *SCN3A*, a subtype commonly referred to as Na_V_1.3 (NM_006922.4)^10,11^. This channel’s pore-forming structure contains four homologous domains (DI-DIV), each consisting of 6 membrane-spanning segments, with the p.R1621Q variant falling in DIV-S4, a key region of voltage sensor (Figure S1D, S8A). The PMG-associated amino acid residue p.R1621 is highly conserved among human VGSC subtype genes (*SCN1A-SCN3A*) and invariant compared to other vertebrate SCN3A orthologs (Figures S1D). The SCN3A c.4862G>A variant has been previously associated with PMG in the literature^12,24^, and is reported as pathogenic in ClinVar (Variation ID: 432534, National Center for Biotechnology Information). *In silico* pathogenicity predictions for the SCN3A c.4862G>A variant was performed using CADD, Revel, SIFT, and PolyPhen2, which all suggest it is likely damaging and disease causing (33.0, 0.916, 0.00, and 0.999 respectively). The SCN3A-p.R1621Q variant modeled in heterologous HEK293T cells is pathogenic^12^.

The first individual (Case A, mosaic variant, 16.67% VAF, 21 of 126 reads, Figure 1A and S1A), a 45-50 year-old woman with bilateral perisylvian PMG (Figures 1C and S1), presented with tonic clonic seizures at 10-15 years, as well as oral motor dysfunction and mild cognitive delay. We first reported this individual in Akula *et al* (Supplement 2)^23^. The second individual (Case B, germline variant, 50% VAF, Figure 1B), is an 5-10 year-old boy with bilateral diffuse PMG, who presented with global developmental delay, significant oral motor dysfunction, strabismus, hypotonia and tonic clonic seizures onset at 5-10 years (Figure 1C). The VAF of the mosaic variant was determined by whole-exome sequencing, with mosaicism further supported by Sanger sequencing (Figure S1). For the germline case, a VAF of 50% was inferred from the *de novo* heterozygous genotype reported by clinical trio exome sequencing, validated with Sanger sequencing (Figure S1). Detailed patient phenotypes are listed in Figure 1, depicting the germline case with generalized PMG, epilepsy, and global developmental delay, while the mosaic case with PMG restricted to the perisylvian region and having a milder developmental phenotype.

**Figure 1.**
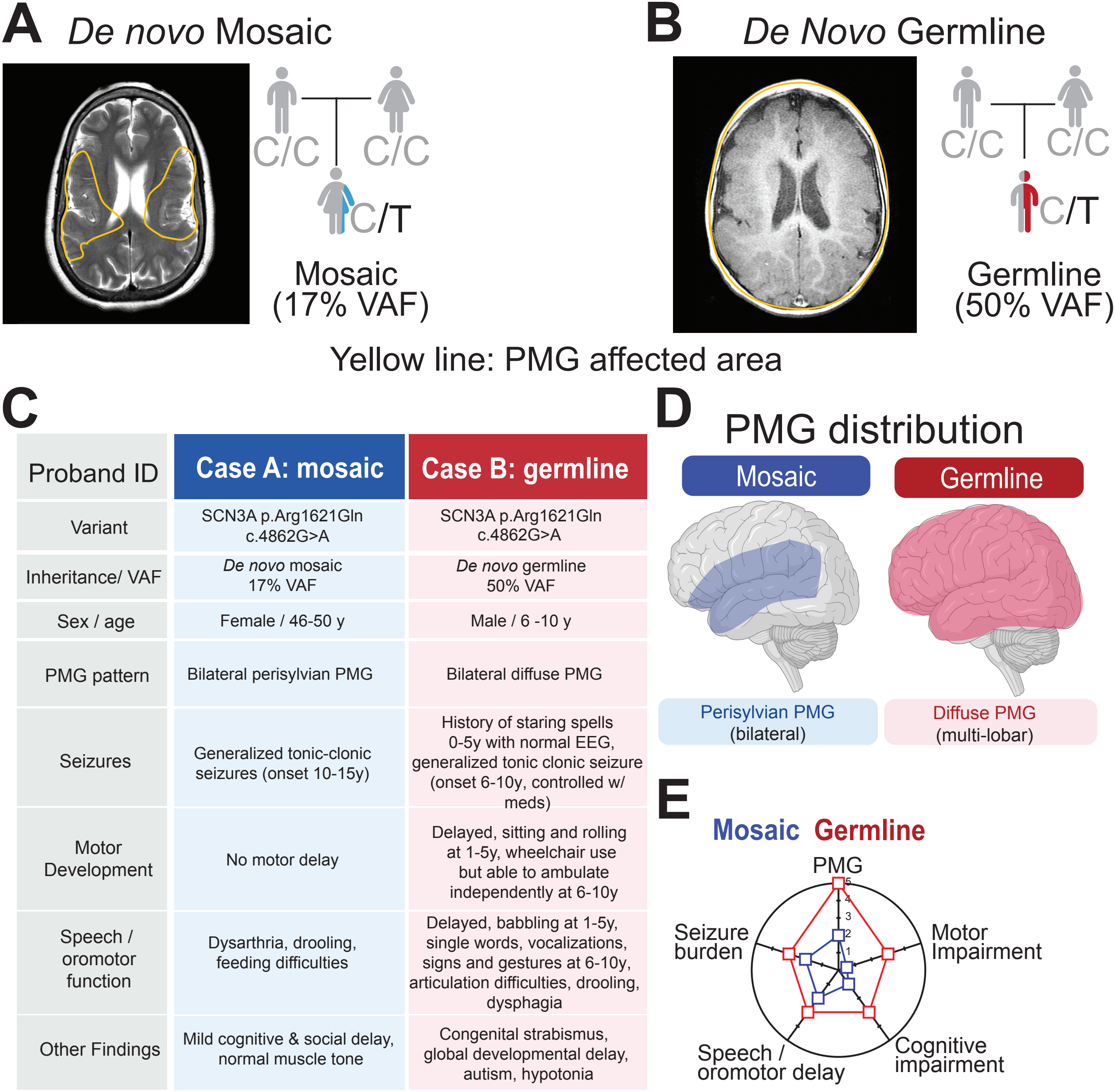
Variable phenotypic presentation of cases with mosaic or germline SCN3A variant R1621Q. A-B. Pedigrees and brain MRI images of individuals carrying a pathogenic missense variant in *SCN3A* (p.R1621Q). Case A carries a *de novo* mosaic variant, while case B carries a *de novo* germline variant. MRI of affected individuals demonstrate increased gyral frequency and loss of normal surface anatomy (sulci), consistent with PMG. Yellow solid outlines denote affected brain regions. See also Figure S1 for genetic validation and clinical phenotype descriptions. C. Comparison of clinical phenotypes between individuals carrying mosaic and germline SCN3A-p.R1621Q variants. D. Cartoon reconstruction shows PMG in the approximate perisylvian area and surrounding language areas, based on MRI analysis. PMG was more extensive in case B, with widespread abnormal sulcation and an anterior-to-posterior severity gradient, whereas case A exhibited more perisylvian restricted PMG. E. Qualitative comparison of the severity of neurological and functional impairments between individuals carrying mosaic and germline SCN3A-p.R1621Q variants, highlighting distinct clinical phenotypic spectrum associated with different variant allele fractions.

### SCN3A variant p.R1621Q results in a GoF increase in persistent sodium current

Heterologous HEK293T cell model studies have shown that MCD-associated SCN3A variants generally exhibit GoF effects, including larger voltage-dependent sodium (Na^+^) inward currents, increased persistent Na^+^ current and a hyperpolarizing (leftward) shift in the voltage-dependent channel activation^10,12,25^. To assess the effect of SCN3A-p.R1621Q in excitatory neurons, we generated neurons via NGN2-directed differentiation^20^ from human induced pluripotent stem cells (hiPSCs), termed iNeurons. Following 30 days of maturation with astrocytes, iNeurons display mature neurite complexity with MAP2 expression, and robust Na^+^ currents in whole-cell voltage clamp recordings (Figure 2A).

**Figure 2.**
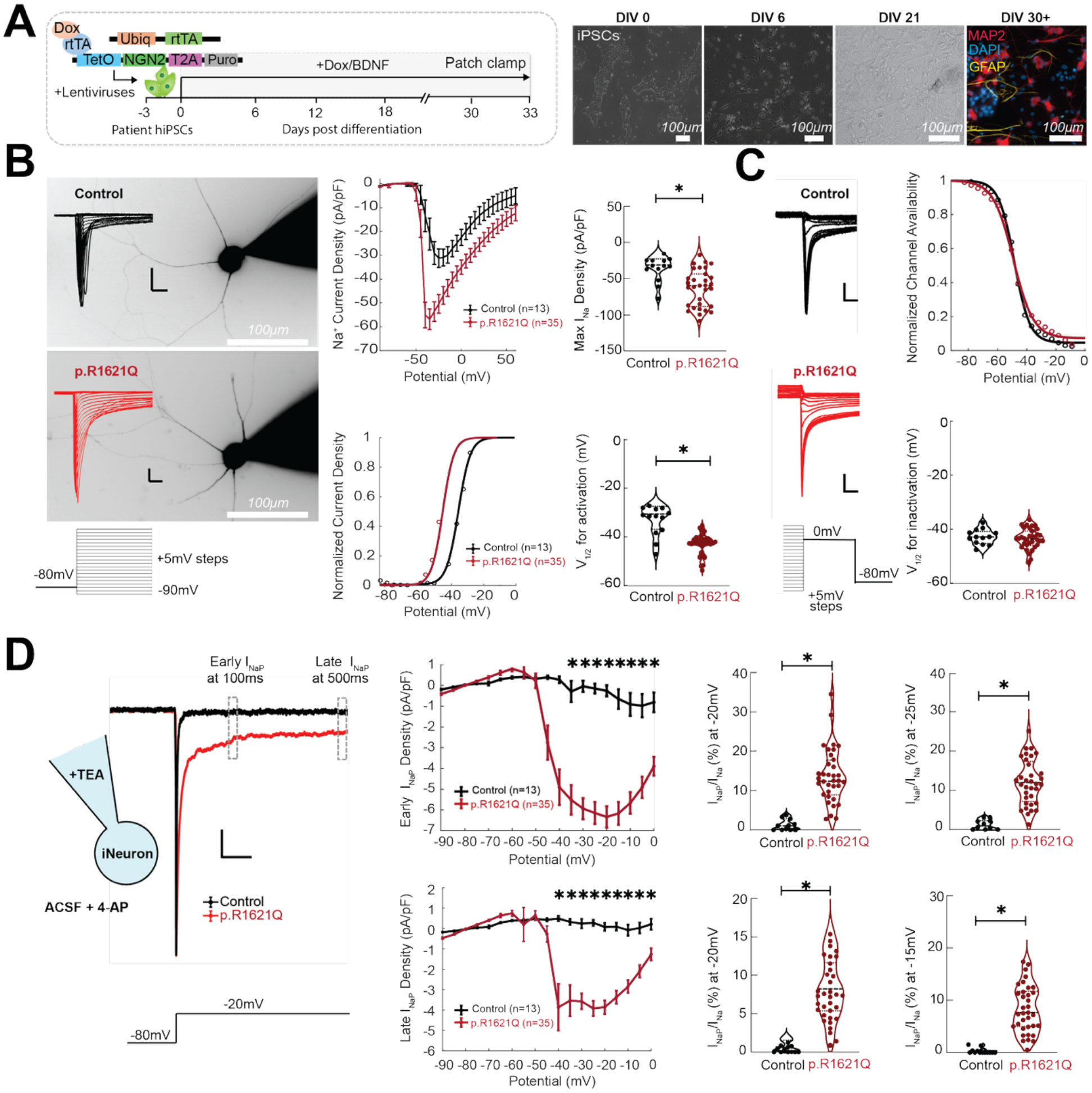
Patient derived neurons demonstrate a GOF phenotype with increased persistent current. A. *Left*, schematic of NGN2 neuronal differentiation of iPSCs from a patient with the SCN3A-p.R1621Q variant. *Right*, representative immunofluorescence images of iPSCs neuronal differentiation with antibody labeling of neuronal-specific markers, microtubule-associated protein 2, MAP2 (red). DAPI (blue) labels nuclei of neurons as well as rat primary astrocytes in co-culture. GFAP (yellow) labels astrocytes (scale bars: 100 µm). B. *Left*, representative epifluorescence images of iNeurons loaded with Alexa-Fluor 488 dye (1 µM) during patch recordings (scale bars: 100 µm). Representative voltage clamp traces evoked by voltage steps (500 ms) from -90 mV to +50 mV at 5 mV increments from a holding potential of -80 mV (scale bars: 2 nA/100 ms). *Top right*, I-V plot showing significantly greater inward Na^+^ current densities in SCN3A-p.R1621Q iNeurons (red) compared with the control iNeurons (black, *p* < 0.005). *Bottom right*, Sigmoidal fits to the inward Na⁺ currents show a leftward shift in voltage-dependent activation in SCN3A-p.R1621Q iNeurons. (95% confidence intervals for the nonlinear least-squares parameter estimates beta). SCN3A-p.R1621Q iNeurons show a more negative V_1/2_ activation value (*p* < 0.0005). C. *Left*, representative voltage clamp traces evoked by a steady-state inactivation protocol consisting of 500 ms conditioning pulses from −90 to +50 mV in 5 mV increments, followed by a 100 ms test pulse to 0 mV (scale bars: 1 nA/100 ms). *Right*, Boltzmann curves fit to the channel availability (95% confidence intervals for the nonlinear least-squares parameter estimates beta). SCN3A-p.R1621Q iNeurons have the same V_1/2_ inactivation value as the control iNeurons. D. *Left*, representative recordings showing inward Na^+^ currents from the control (black) and SCN3A-p.R1621Q iNeurons (red) in response to depolarization to −20 mV from a −80 mV holding potential in vehicle (K^+^ currents blocked by the Tetraethylammonium chloride, TEA 15 mM and 4-Aminopyridine, 4-AP 1 mM). Early and late persistent currents were measured at 100 ms and 500 ms, respectively, during a depolarizing voltage step from −80 mV to −20 mV (scale bars: 1 nA/100 ms). *Top middle*, early persistent Na^+^ current density plots showing SCN3A-p.R1621Q iNeurons (red) have larger persistent Na^+^ current densities compared with the control iNeurons (black). *Bottom middle*, late persistent Na^+^ current density plots showing SCN3A-p.R1621Q iNeurons (red) have larger persistent Na^+^ current densities compared with the control iNeurons (black). *Right*, summary data demonstrating increased the persistent current / peak transient current ratio (I_NaP_/I_Na_, %) in SCN3A-p.R1621Q iNeurons relative to the control across depolarizing steps from −25 mV to −15 mV. Data points represent individual cells, with bars representing mean per condition ± SEM. Statistical comparisons between groups were made using two-tailed unpaired t-tests with Welch’s correction; *p* < 0.05 were considered significant. See Table S1 and S2 for statistics.

In voltage clamp, SCN3A-p.R1621Q iNeurons displayed significantly larger peak Na^+^ currents and peak Na^+^ current densities, relative to the control iNeurons (PGP1 cell line), with a maximum peak inward Na^+^ current density of approximately −63 pA/pF in SCN3A-p.R1621Q iNeurons (Figure 2B, Table S1). Voltage-dependence of activation was also leftward shifted (more hyperpolarized), with a half-activation potential (V_1/2_) of -44 mV (Table S1) in SCN3A-p.R1621Q iNeurons, approximately 10 mV more negative than that of control iNeurons (-35 mV, Table S1), indicating Na^+^ channel activation occurs closer to resting potential and further supporting a GoF phenotype in SCN3A-p.R1621Q iNeurons. Moreover, the activation slope factor of SCN3A-p.R1621Q iNeurons was significantly decreased, resulting in a steeper steady-state activation curve, indicating increased voltage sensitivity of channel activation (Figure S6A). Consistent with the I-V analysis, Boltzmann fitting of the normalized conductance–voltage (G-V) relationships confirmed a hyperpolarizing shift in voltage-dependent activation in SCN3A-p.R1621Q iNeurons (Figure S6A). In contrast, the voltage dependence of fast inactivation and half inactivation potential were unaffected (Figure 2C).

We next examined whether persistent Na^+^ currents were also affected in SCN3A*-*p.R1621Q iNeurons. Voltage-clamp recordings revealed an obvious increase in the non-inactivating inward Na⁺ current during prolonged depolarizing voltage steps, compared with the control iNeurons (Figure 2D). Specifically, early persistent Na^+^ current density (early I_NaP_) was significantly higher in SCN3A-p.R1621Q iNeurons than in control iNeurons (Figure 2D). Similarly, late persistent Na^+^ current density (late I_NaP_) in SCN3A-p.R1621Q iNeurons was higher than in control iNeurons (Figure 2D). As in previous studies^25,26^, we normalized the persistent current to the overall magnitude of Na⁺ current by expressing the persistent Na⁺ current as a percentage of the peak of the transient Na⁺ current (I_NaP_/I_Na_). To characterize the time-dependent decay of the persistent Na⁺ current during sustained depolarization, we quantified both early (100 ms) and late (500 ms) persistent current components relative to the peak transient Na⁺ current, allowing assessment of the residual Na⁺ current at different stages of the voltage step^11^. At −20 mV, the early I_NaP_/I_Na_ ratio was 14 ± 1% in SCN3A-p.R1621Q iNeurons, significantly higher than in control iNeurons (∼1%, *p* < 0.0001, Table S1). The percentage of late persistent current to peak transient current (described as late I_NaP_/I_Na_) was similarly increased, reaching approximately 8.3 ± 0.4% in SCN3A-p.R1621Q iNeurons, compared with approximately 1% in controls (*p* < 0.0001; Table S1).

Together, the increased peak Na⁺ current density, hyperpolarizing shift in channel activation, and larger persistent Na⁺ current demonstrate that SCN3A-p.R1621Q shows a significant GoF phenotype in human iPSC derived excitatory neurons. Despite these functional alterations in Na⁺ currents, no significant differences were detected in cell capacitance (*p* = 0.19) or input resistance (*p* = 0.07) between SCN3A-p.R1621Q and control iNeurons (Table S1).

### SCN3A variant p.R1621Q shifts stimulus induced excitability in iNeurons

To assess the electrophysiological impact of SCN3A-p.R1621Q variant on neuronal excitability, we next performed current-clamp recordings. Na_V_1.3 is known to play a critical role in neuronal firing and action potential (AP) kinetics^25,27^. To characterize the bursting and intrinsic excitability properties of SCN3A-p.R1621Q iNeurons, we applied a wide range of currents (from –10 to 180 pA, in 10-pA increments, 500 ms) to generate sustained depolarizations and repetitive AP firing (Figure 3A).

**Figure 3.**
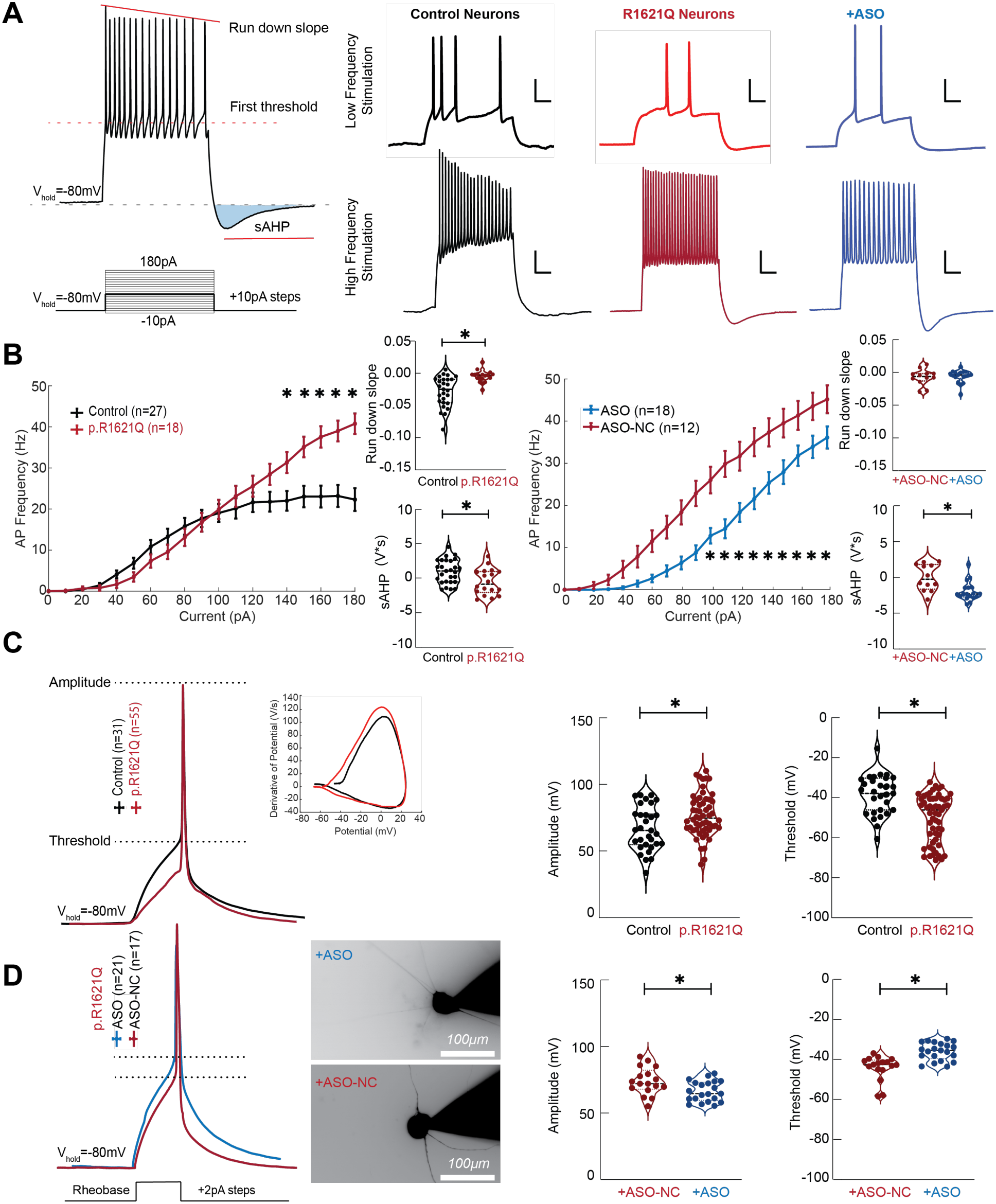
SCN3A-p.R1621Q iNeurons exhibit altered intrinsic excitability that is partially rescued by ASO treatment. A. *Left*, representative AP (action potential) burst of a p.R1621Q neuron at V_hold_= -80 mV in response to prolonged current injection ranging from -10 pA to +180 pA, +10-pA steps, 500 ms (scale bars: 20 mV/100 ms). *Right*, representative AP response profiles of the control (black), SCN3A-p.R1621Q (red) and SCN3A-p.R1621Q with 10-day ASO treatment (blue) iNeurons at low- and high-frequency stimulation (20 pA and 120 pA, respectively). B. *Left*, input-output curves showing AP firing frequency as a function of input current reveals that SCN3A-p.R1621Q iNeurons (red) fire significantly higher frequencies at large current injections compared to the control (black). Summary data showing the run-down slope and RMP-referenced sAHP in control (black) and SCN3A-p.R1621Q (red) iNeurons. *Right*, input–output excitability curves of ASO- (blue) and ASO-NC- (red) treated SCN3A-p.R1621Q iNeurons. ASO treatment reduced excessive high-frequency firing in SCN3A-p.R1621Q iNeurons, consistent with a partial functional rescue. C. *Left*, the representative AP and average-phase from control (black) and SCN3A-p.R1621Q (red) iNeurons at DIV 30. APs were elicited by 40 ms incremental current injections until rheobase current (first firing) was achieved. *Right*, SCN3A-p.R1621Q iNeurons (red) show larger amplitude (*p* < 0.005) relative to control (black). SCN3A-p.R1621Q iNeurons (red) display a more hyperpolarized AP threshold compared to control (black, *p* < 0.005). D. *Left*, the representative AP of SCN3A-p.R1621Q iNeurons following 10-day ASO- (blue) and ASO-NC- (red) at DIV 30. Representative epifluorescence images of iNeurons loaded with Alexa-Fluor 488 dye (1 µM) during patch recordings (scale bars: 100 µm). *Right*, ASO treatment (blue) partially reduced the increased AP amplitude, and shifted the AP threshold to more depolarized potentials in SCN3A-p.R1621Q iNeurons compared with ASO-NC treatment (red). Shown are values from individual cells, with bars representing mean per condition ± SEM. Significance was assessed by Welch’s t-test between two groups, *p* < 0.05. See Table S3 and S4 for statistics.

In SCN3A-p.R1621Q iNeurons, we observed a stimulus-dependent shift in the input–output AP firing curves. At low current injections, the input-output firing curves of SCN3A-p.R1621Q and control iNeurons largely overlapped (Figure 3B). In contrast, at higher current injections, iNeurons carrying SCN3A-p.R1621Q variant fired APs at a higher frequency than the control (Figure 3B, *p* < 0.05), indicating enhanced repetitive firing under suprathreshold depolarizations. SCN3A-p.R1621Q iNeurons also improved run-down slope between spikes during sustained current injection (Figure 3B), demonstrating an enhanced ability to maintain repetitive firing. Because of the improved run-down and increased dynamic range of input-output AP spiking (Figure 3B, Table S5), we next explored the slow afterhyperpolarization (sAHP, Figure 3A). sAHPs are frequency-dependent and critical to neuron firing, as they are generated following trains of synaptic input and burst AP firing, and are mainly carried by K^+^ channels^28^. SCN3A-p.R1621Q iNeurons displayed an enhanced resting membrane potential (RMP) referenced sAHP, as reflected by a significantly more negative RMP-sAHP integral compared with control iNeurons (Figure 3B, Table S5), demonstrating increased hyperpolarization elicited by sustained firing. SCN3A-p.R1621Q iNeurons also exhibited significantly increased outward K^+^ current densities compared with control iNeurons (Figure S2, Table S7). Together, these findings demonstrate that SCN3A-p.R1621Q alters intrinsic firing properties by promoting enhanced repetitive firing during depolarized states and enhancing the RMP-referenced post-burst hyperpolarization.

Additionally, we analyzed single AP kinetic properties. AP threshold, a critical Na^+^ channel-dependent biophysical parameter, is the minimum membrane potential required to trigger an AP during current injection (Figure 3C)^25^. SCN3A-p.R1621Q iNeurons exhibited a significantly more negative (hyperpolarized) AP voltage threshold (SCN3A-p.R1621Q iNeurons: -50 ± 1.6 mV, Table S3) compared to control iNeurons (iNeurons: -38 ± 1.7 mV, Table S3), indicating increased intrinsic excitability (Figure 3C). This result demonstrated that the SCN3A-p.R1621Q variant results in enhanced spike initiation, consistent with increased neuronal excitability^20^.

The AP rheobases, calculated as the minimum input current (in pA) necessary to evoke an AP at a holding potential of V_m_ = -80 mV, was comparable between genotypes, with no obvious difference observed between SCN3A-p.R1621Q and control iNeurons (Table S3). Notably, the AP amplitude, calculated as the potential difference between threshold and the AP peak (Figure 3C), was significantly higher in SCN3A-p.R1621Q iNeurons compared to controls (control iNeurons: 66 ± 2.9 mV, n = 31; SCN3A-p.R1621Q iNeurons: 76 ± 2.1 mV, n = 55, *p* = 0.006, Table S3), suggesting improved depolarization during AP initiation. Consistent with the AP amplitude results, the upstroke slope of SCN3A-p.R1621Q iNeurons was approximately twofold greater than that of control iNeurons (Table S3), further supporting increased Na^+^-dependent depolarization.

### *In vitro* ASO treatment recovers excitability shifts in SCN3A-p.R1621Q iNeurons

We explored whether ASO treatment could reduce the increased firing phenotype observed in SCN3A-p.R1621Q iNeurons. We designed an allele-nonspecific 5–10–5 MOE gapmer targeting *SCN3A* and screened for robust *SCN3A* RNA knockdown via RNase H mediated decay, without disruption of other sodium channel subtypes, including *SCN1A*, *SCN2A* and *SCN8A* (Figure S6D). Following 10 days of SCN3A-targeting ASO treatment in iNeurons (10 μM), as well as negative control ASO (NC-ASO), the ASO significantly reduced the elevated firing frequencies observed at higher current injections in SCN3A-p.R1621Q iNeurons, partially recovering the input–output relationship toward control levels (Figure 3B). ASO treatment did not significantly alter spike-frequency run-down (Figure 3B, Table S6), suggesting that its effect on repetitive firing was primarily manifested as a reduction in excessive high-frequency firing rather than a broad normalization of firing dynamics. Notably, ASO treatment did not reduce the enhanced RMP-sAHP observed in SCN3A-p.R1621Q iNeurons, but instead increased the RMP-sAHP amplitude (Figure 3B). Importantly, ASO did not reduce peak Na⁺ current, but showed a reduction in persistent Na⁺ currents at selected membrane potentials (Figures S7B and S6). In contrast, ASO treatment did not significantly alter persistent Na⁺ currents in control iNeurons (Figure S7C).

Next, we examined the effects of ASO treatment on single AP properties in SCN3A-p.R1621Q iNeurons using a minimal stimulation protocol (Figure 3D). The AP threshold was significantly shifted toward less negative potentials following ASO treatment (ASO: -36 ± 0.9 mV, n = 21; ASO-NC: -44 ± 1.4 mV, n = 17, *p* < 0.0001, Table S4). We also observed a smaller AP amplitude in ASO treated SCN3A-p.R1621Q iNeurons relative to the ASO-NC (Figure 3D).

Together, these results indicate that ASO treatment significantly changed AP properties in SCN3A-p.R1621Q iNeurons, including a shift toward a less negative AP threshold, and decreased AP amplitude. ASO treatment partially rescued the firing phenotype by suppressing excessive high-frequency firing, while other intrinsic properties, including run-down between spikes and the RMP-sAHP, remained largely uncorrected. These findings are consistent with a partial modification of the altered intrinsic excitability phenotype following ASO treatment.

Additionally, morphological analysis of iNeurons prior to patch-clamp recordings revealed no significant differences in dendritic complexity (as measured by Sholl analysis), soma area, or maximum neurite length between control and SCN3A-p.R1621Q iNeurons (Figure S3A). Similarly, no statistically significant differences in these morphological features were observed between ASO- and ASO-NC-treated iNeurons (Figure S3A).

### Increasing mosaic fraction *in vitro* results in disrupted neuronal activity

To investigate variant-fraction-dependent changes in neuronal network activity *in vitro*, we generated mixed cultures containing increasing proportions of SCN3A-p.R1621Q iNeurons and healthy control PGP1 iNeurons. We used PGP1 iNeurons as a common reference population across mixing conditions, maintaining the total neuronal number and astrocyte input while varying the proportion of patient-derived neurons. Spontaneous extracellular spikes were recorded using MEAs from DIV 12 to 32 (Figure 4A). This known genetic line (PGP1) design provided a consistent background for assessing composition-dependent changes in population activity in an otherwise healthy circuit. In every MEA well there was a total of 40,000 neurons, co-cultured on a layer of 20,000 healthy astrocytes, with 6 composition ratios of SCN3A-p.R1621Q iNeurons from 0% (all healthy control), 15%, 25%, 50%, 75%, or 100% (all SCN3A-p.R1621Q variant) of the total neuron population (Figure 4A). Because the SCN3A-p.R1621Q variant is heterozygous, the percentage of the variant in neurons in the well represents the VAF. Therefore, cultures containing 100%, 75%, 50%, 25%, 15%, and 0% heterozygous SCN3A-p.R1621Q variant containing neurons would correspond to expected VAFs of approximately 50%, 37.5%, 25%, 12.5%, 7.5%, and 0%, respectively. For clarity, all percentages are shown as the expected VAF unless otherwise specified.

**Figure 4.**
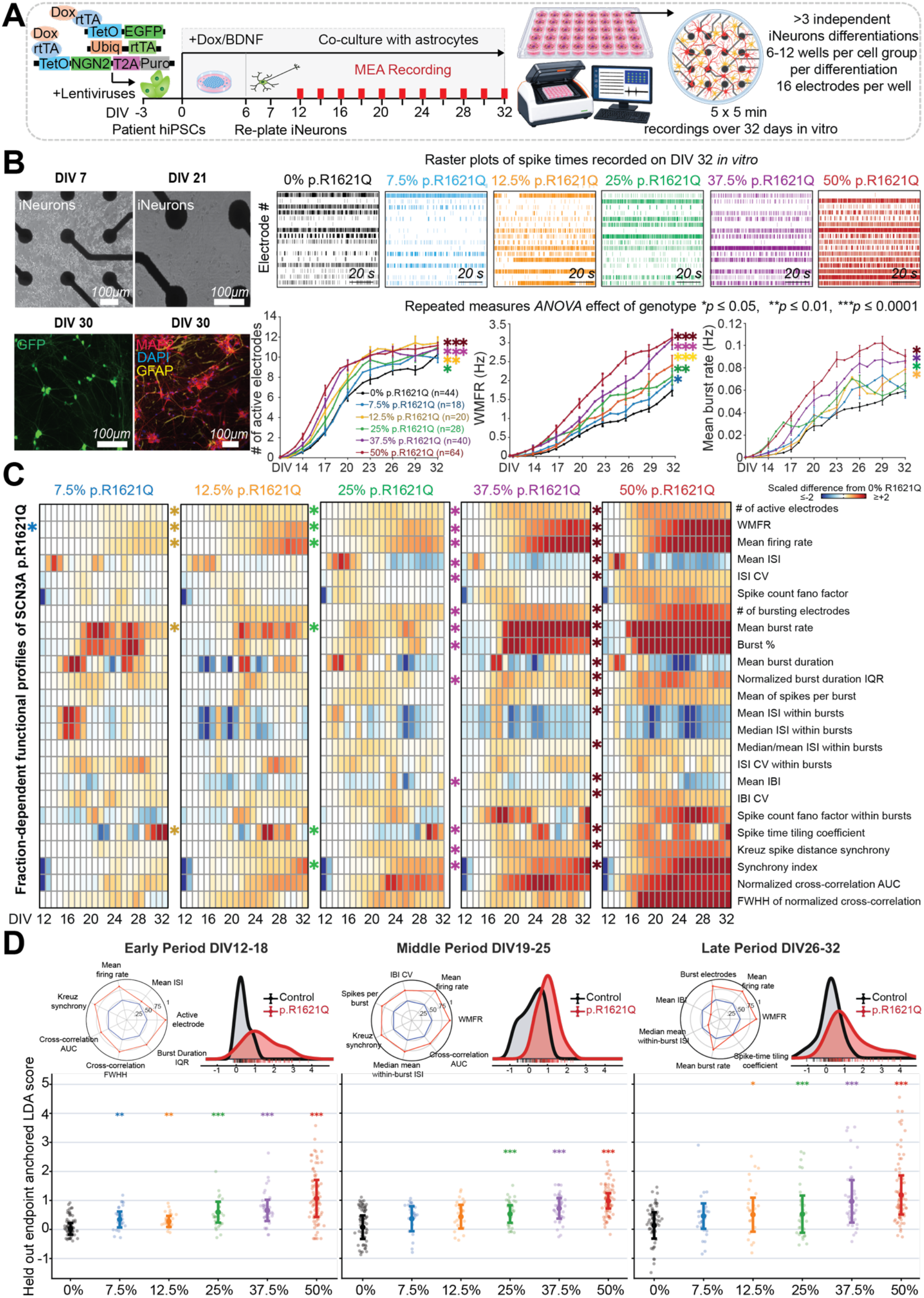
SCN3A-p.R1621Q variant drives fraction-dependent hyperexcitability. A. Schematic of the MEA recording workflow. A 48-well MEA plate with 16 electrodes per well and the recording timeline with iNeurons are illustrated. Red ticks indicate days when half of the neuronal culture media was replaced with fresh media. Data were collected from 9 plates across 6 independent cortical neurons differentiations. Spontaneous activity of neurons was recorded for 5 min at each time point over 32 days in culture. B. *Left*, representative images of iPSCs and iNeurons co-cultured with rat primary astrocytes. Immunocytochemistry for MAP2 (red) labels soma and dendrites, DAPI (blue) labels nuclei of neurons as well as rat primary astrocytes, and GFAP (yellow) labels astrocytes (scale bars: 100 µm). *Top Right*, representative spike-activity raster plots showing spontaneous activity across 20 s from 6 iNeuron groups (containing different percentage of SCN3A-p.R1621Q variant iNeurons) at DIV 32. Each row represents one of 16 electrodes; black ticks indicate single spikes. *Bottom Right*, longitudinal analysis of the number of active electrodes per well showed SCN3A-p.R1621Q neurons (red) recruited a larger fraction of active electrodes during the first ∼20 days of spontaneous activity relative to control (black), indicating earlier onset of activity. SCN3A-p.R1621Q neurons exhibited a variant-fraction-dependent increase in spontaneous firing and bursting activity, as reflected by WMFR and mean burst rate, respectively. Specifically, WMFR was obtained from the Axion-derived feature output and represents the mean firing rate across electrodes exceeding the minimum spike-rate criterion configured during the original MEA analysis. Mean burst rate was obtained from the Axion-derived feature output and represents the average frequency of bursts detected across active electrodes. Statistical significance was assessed using repeated-measures ANOVA for the effect of genotype (*p* < 0.05). Data are presented as mean ± SEM, with the number of replicate wells indicated in each panel. C. Heatmaps showing scaled differences in functional features across 6 iNeuron groups (containing different proportions of SCN3A-p.R1621Q variant iNeurons) from DIV 12 to DIV 32. Positive values (red) indicate up-regulation feature values relative to control iNeurons, while negative values (blue) indicate down-regulation feature values. Statistical significance was assessed using repeated-measures ANOVA, followed by correction for multiple comparisons. Significance was defined as Bonferroni-adjusted *p* < 0.0005 and BH-FDR-adjusted *q* ≤ 0.05. D. *Top*, the representative features selected for LDA of control (black) and variant (red) iNeurons during early, middle, and late stages of neuronal development. Radar plots with 7 features are shown for descriptive visualization only. Values represent the plate-balanced common-language effect size, Probability (50% > 0%), where 0.5 indicates no directional difference. The 7-feature display subset was selected after model fitting and did not affect cross-validation performance, phenotype-score construction, or statistical inference; all primary analyses used the complete fold-specific selected feature panels. *Bottom*, the LDA scores across all 6 groups reveal a variant-fraction-dependent shift toward the disease-associated functional phenotype. Higher values indicate a more disease-like phenotype, whereas lower values indicate a more control-like phenotype. Statistical significance was assessed using repeated-measures ANOVA for the effect of genotype (*p* < 0.05), followed by correction for multiple comparisons. Data are presented as mean ± SEM, with the number of replicate wells indicated in each panel.

To ensure our mosaic neuronal cultures were comparable for longitudinal MEA, neuron density was analyzed beginning at DIV 7 and observed to be comparable across all VAF 6 groups (∼40,000 neurons per well), suggesting similar initial neuronal densities across the different VAF conditions (Figure S4C). We next assessed the time course in the recruitment of active electrodes across the 6 VAF groups. The 50% VAF SCN3A-p.R1621Q iNeuron group exhibited the greatest number of active electrodes at early and middle developmental stages, particularly from DIV 12 to 26, indicating an earlier onset of robust neuronal activity compared with other cultures containing lower SCN3A-p.R1621Q fractions (Figure 4B). The 37.5% VAF SCN3A-p.R1621Q iNeuron group also exhibited increased numbers of active electrodes relative to those with lower VAFs. The active electrodes of the 12.5% and 25% groups showed substantial overlap during the early recording period. In contrast, the 7.5% SCN3A-p.R1621Q iNeuron group had similar active electrodes as the 0% control group in early development period (Figure 4B). Notably, by the final recording time point (DIV 32), the numbers of active electrodes were comparable across all 6 groups, suggesting that the differences observed at earlier time points reflected earlier functional activation rather than a persistent difference (Figure 4B).

We next evaluated the impact of increasing SCN3A-p.R1621Q iNeuron ratios (50%, 37.5%, 25%, 12.5%, 7.5%, and 0%) on neuronal activity by quantifying single-electrode MEA metrics across different time points. Representative raster plots revealed progressively elevated spontaneous firing in cultures containing higher fractions of SCN3A-p.R1621Q iNeurons, compared with the control group (0%, Figure 4B). Mean firing rate represents overall well activity, while weighted mean firing rate (WMFR) reflects firing activity among active electrodes. WMFR was obtained from the Axion-derived feature output and represents the mean firing rate across electrodes exceeding the minimum spike-rate criterion configured during the original MEA analysis. Both mean firing rate and WMFR increased with increasing fractions of SCN3A-p.R1621Q iNeurons in the cultures (Figure 4B, S4B), indicating a fraction-dependent effect of the variant on spontaneous activity. Because MEA recordings reflect the collective activity of interconnected neuronal populations rather than the activity of individual neurons in isolation, these findings indicate that increasing SCN3A-p.R1621Q burden significantly increases population-level excitability. In contrast to the developmental convergence observed in active electrode number, differences in firing activity among the 6 groups remained evident throughout the longitudinal recording period.

Cultures containing SCN3A-p.R1621Q iNeurons also exhibited increased burst activity (Figure S4A). Quantification of bursting metrics revealed significant increases in both the percentage of spikes occurring within bursts (described as Burst %) and burst frequency with increasing fractions of SCN3A-p.R1621Q iNeurons (Figure 4B, S4B). These findings indicate a fraction-dependent effect of SCN3A-p.R1621Q burden on bursting activity at the population level. Interestingly, unlike the sustained differences in spontaneous firing rate, differences in bursting activity became less pronounced toward the end of the recording course. Together, these findings demonstrate a variant fraction-dependent effect of SCN3A-p.R1621Q variant on neuronal development and activity. Cultures with low SCN3A-p.R1621Q variant fractions, particularly the 7.5% group, remained largely control-like phenotype, whereas progressively stronger differences emerged with increasing SCN3A-p.R1621Q variant fractions, resulting in a more pronounced disease-associated phenotype.

### A comprehensive computational framework reveals fraction-dependent functional profiles in SCN3A-p.R1621Q neuronal activities

Our longitudinal MEA dataset comprised millions of extracellular spikes recorded from control and SCN3A-p.R1621Q iNeuron cultures over DIV 12-32 across 6 independent differentiations. From these recordings, we identified 24 functional features that collectively captured multiple aspects of population-level neuronal activity, including spontaneous firing, firing regularity, bursting, and synchrony. To comprehensively characterize the temporal and fraction-dependent neuronal phenotypes associated with SCN3A-p.R1621Q, we applied a computational framework (adapted from Simkin *et al*. 2025)^29^. MEA-derived features were scaled to the mean of the 0% control group at DIV 32 to minimize batch effects and enable comparisons across parameters, followed by subtraction of the mean scaled control value at each time point. The resulting normalized feature profiles were visualized as heatmaps, enabling comparison of multiparametric neuronal activity across the 6 mosaic-fraction groups and developmental time points (Figure 4C).

Statistical analysis of the processed high-dimensional dataset identified 18 functional features that were significantly altered in the 50% SCN3A-p.R1621Q group compared with the control group (0%) (repeated-measures ANOVA, Bonferroni-corrected significance threshold of *p* < 0.0005 and BH-FDR-adjusted *q* ≤ 0.05). The 50% SCN3A-p.R1621Q cultures showed earlier recruitment of active electrodes and persistently increased spontaneous firing, as reflected by increased mean firing rate and weighted mean firing rate. Increased firing was accompanied by greater firing irregularity, as indicated by increased ISI CV and spike count Fano factor. Bursting activity was also enhanced, characterized by greater numbers of bursting electrodes, higher burst rates, and a larger proportion of spikes occurring within bursts (Figure 4C). Multiple measures of synchrony, including Kreuz SPIKE-distance synchrony, synchrony index, and normalized cross-correlation AUC, were also increased, with several synchrony-related differences becoming more prominent at later developmental stages. Together, these findings demonstrate that 50% SCN3A-p.R1621Q group exhibit an early-emerging and persistent hyperexcitability phenotype characterized by increased spontaneous firing, enhanced and irregular bursting, and altered synchrony.

Importantly, these functional differences progressively decreased with lower SCN3A-p.R1621Q fractions. The 37.5% SCN3A-p.R1621Q group exhibited a phenotype largely similar to that of the 50% SCN3A-p.R1621Q group, with 14 significantly altered functional features. The 12.5% and 25% SCN3A-p.R1621Q groups showed great overlapping profiles, with approximately 5 to 6 significantly altered features relative to the control group (0%). In contrast, the 7.5% group remained largely control-like, with few features showing significant differences from the control group. Thus, increasing SCN3A-p.R1621Q burden was associated with progressively broader and more pronounced alterations in population-level neuronal function. Among these changes, firing-related features showed particularly robust fraction-dependent increases, indicating that elevated spontaneous neuronal activity represents a prominent component of the SCN3A-p.R1621Q iNeuron phenotype.

Collectively, these multiparametric analyses reveal both fraction- and time-dependent effects of SCN3A-p.R1621Q on population-level neuronal function. Low SCN3A-p.R1621Q variant fractions remained largely control-like, whereas increasing SCN3A-p.R1621Q variant fractions progressively shifted cultures toward a hyperexcitable disease-like state, affecting firing dynamics, bursting behavior, and population-level synchrony. These findings suggest that the functional consequences of SCN3A-p.R1621Q mosaicism are determined not only by the presence of variant neurons, but also by their relative abundance within the neuronal network.

### LDA reveals variant-fraction-dependent separation of SCN3A-p.R1621Q neuronal phenotypes

To characterize overall phenotypic differences across multiple functional parameters, a composite disease score was created using linear discriminant analysis (LDA, adapted from Fink *et al*., 2024)^30^. LDA integrates multiple functional features by projecting them onto a single discriminant axis that maximizes separation between control and disease phenotypes (Figure 4D). We applied this approach to determine the minimum fraction of SCN3A-p.R1621Q neurons required to shift population-level activity from a control-like toward a disease-like phenotype. To account for the developmental evolution of neuronal activity, recordings were analyzed separately during early (DIV 12-18), middle (DIV 19-25), and late (DIV 26-32) developmental periods (Figure 4D).

During the early developmental period, all 5 SCN3A-p.R1621Q iNeuron-containing groups exhibited significantly increased LDA scores relative to the control group (0%), with progressively greater shifts observed at higher variant fractions (Figure 4D). This early separation indicates that even low fractions of variant neurons can produce detectable alterations in the multiparametric neuronal phenotype during early development. As the neurons matured, however, a clearer variant fraction-dependent separation emerged. During the middle developmental period, the 7.5% and 12.5% SCN3A-p.R1621Q groups exhibited control-like phenotypes, whereas the 25%, 37.5%, and 50% SCN3A-p.R1621Q groups progressively shifted toward the disease-like end of the LDA axis. A similar pattern was observed during the late developmental period. Specifically, the 7.5% SCN3A-p.R1621Q group remained largely control-like, whereas the 25% and 37.5% groups exhibited increasingly disease-like phenotypes. Notably, the 12.5% group showed an intermediate phenotype that became more apparent during the late developmental period, suggesting that the functional impact of lower variant fractions may emerge progressively as neurons mature (Figure 4D).

Collectively, these analyses revealed a strong fraction-dependent SCN3A-p.R1621Q neuronal phenotype, with increasing proportions of variant neurons producing progressively greater shifts along the composite disease axis. Although significant differences were first detectable at lower variant fractions (7.5%), a more robust, consistent, and persistent disease-like phenotype was observed at higher variant fractions (12.5-25%). These findings suggest a fraction-dependent emergence of sustained population-level dysfunction, while also demonstrating that the phenotypic consequences of SCN3A-p.R1621Q mosaicism are developmentally dynamic.

### Increasing SCN3A-p.R1621Q mosaic fraction determines spontaneous neuronal calcium activity

To complement the population-level activity measured by MEA, we performed GCaMP8f-based calcium (Ca^2+^) imaging. iNeurons expressing GCaMP8f and co-cultured with rat astrocytes were imaged using the ImageXpress High-Content Imaging System. GCaMP8f fluorescence signals were recorded at 10 Hz to monitor intracellular Ca²⁺ events over time (Figure 5A). Regions of interest (ROIs) corresponding to the soma of neurons were identified using a custom ImageXpress analysis script following a few rules, including soma area, minimum and maximum width, the Ca^2+^ signal intensity (Figure 5A). Ca^2+^ activity parameters were averaged across neurons within each well, and statistical analyses were performed at the well level.

**Figure 5.**
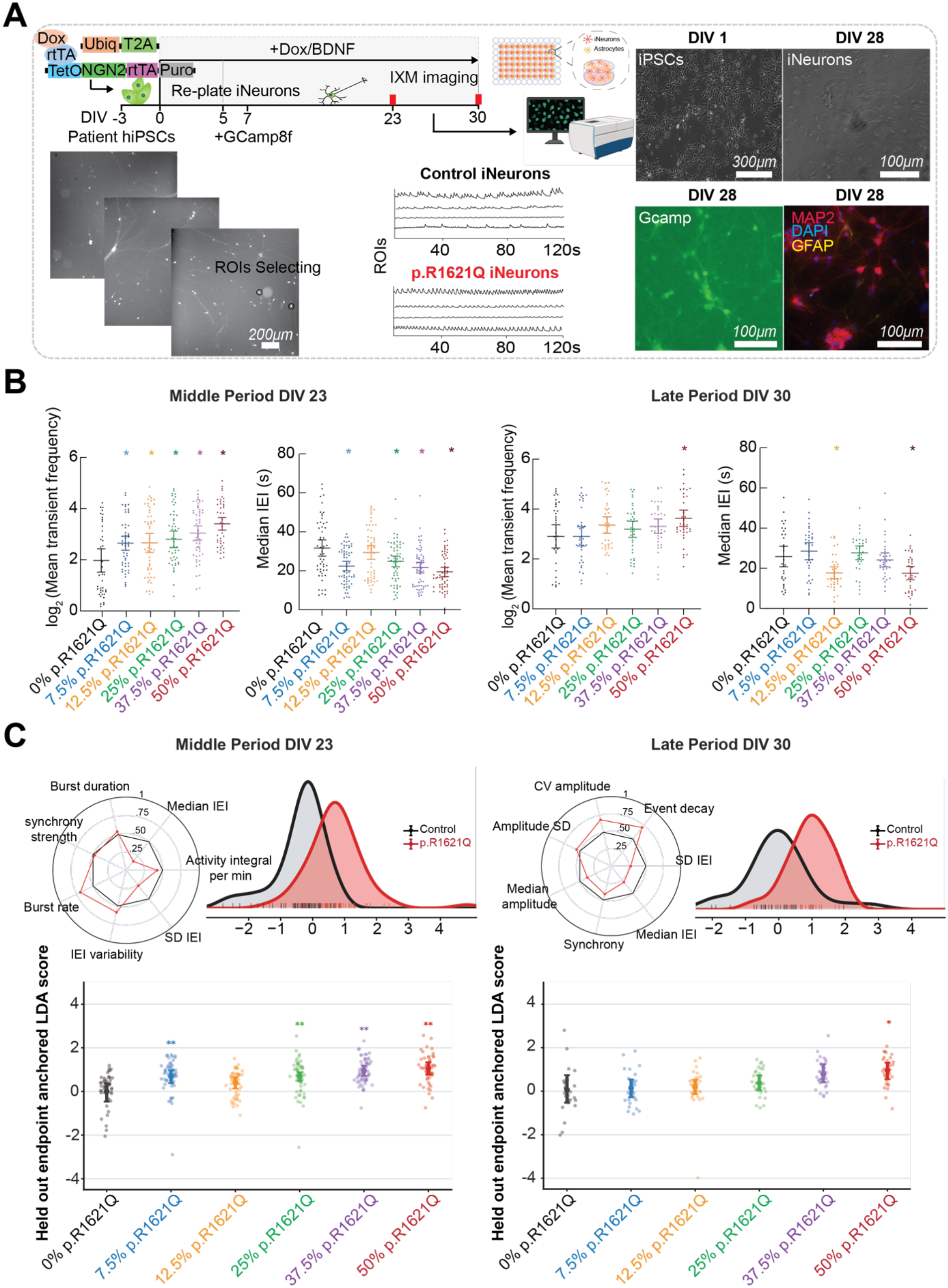
SCN3A-p.R1621Q variant shows fraction–dependent alterations in spontaneous Ca^2+^ activity in iNeurons. A. *Top*, schematic of the iNeuron differentiation and Ca^2+^-imaging workflow. Representative brightfield, GCaMP, and immunocytochemistry images of iNeurons are shown at DIV 28. Immunostaining for MAP2 (red), DAPI (blue), and GFAP (yellow) identifies neurons, nuclei, and astrocytes, respectively. Representative GCaMP fluorescence image and single-cell regions of interest (ROIs) with corresponding spontaneous Ca^2+^ traces are shown for control and SCN3A-p.R1621Q iNeurons. B. Single-cell analysis of spontaneous Ca^2+^ activity at DIV 23 and DIV 30 across 6 groups containing increasing VAFs of SCN3A-p.R1621Q iNeurons (0%, 7.5%, 12.5%, 25%, 37.5%, and 50%). Mean transient frequency (*left*) and median inter-event interval (IEI, *right*) were quantified separately during the middle and late periods of the recording. Each point represents the mean value of an individual well, with summary data presented as mean ± SEM. Colored * indicates significant differences relative to the 0% SCN3A-p.R1621Q control group (*p* < 0.05). C. Multivariate analysis of Ca^2+^-imaging phenotypes using endpoint-anchored LDA. *Top*, representative radar plots show the relative contributions of functional Ca^2+^-imaging features to discrimination between control and SCN3A-p.R1621Q iNeurons during the middle and late recording periods. Values represent the plate-balanced common-language effect size, Probability (50% > 0%), where 0.5 indicates no directional difference. The 7-feature display subset was selected after model fitting and did not affect cross-validation performance, phenotype-score construction, or statistical inference; all primary analyses used the complete fold-specific selected feature panels. Density plots show the distributions of held-out endpoint-anchored LDA scores for control (black) and 50% SCN3A-p.R1621Q (red) iNeurons used to define the control and disease-like endpoints. *Bottom*, held-out endpoint-anchored LDA scores across the 6 groups containing increasing VAFs of SCN3A-p.R1621Q iNeurons. Positive shifts in LDA score indicate a functional phenotype increasingly similar to the 50% SCN3A-p.R1621Q endpoint. Statistical significance was assessed using repeated-measures ANOVA for the effect of genotype (*p* < 0.05), followed by correction for multiple comparisons. Data are presented as mean ± SEM, with the number of replicate wells indicated in each panel.

Consistent with the MEA findings, Ca^2+^ imaging revealed a variant fraction-dependent increase in spontaneous neuronal activity. During the middle developmental period (DIV 23), all 5 groups containing SCN3A-p.R1621Q iNeurons exhibited significantly higher transient frequencies than the control group (0%), indicating that activity generally increased as the proportion of variant neurons increased (Figure 5B). During the late developmental period (DIV 30), however, only the 50% SCN3A-p.R1621Q group showed a significant increase in transient frequency relative to the control group (0%), indicating that differences in spontaneous events became less pronounced as neurons matured (Figure 5B).

In parallel, median inter-event interval (IEI), which reflects the temporal spacing between consecutive Ca²⁺ transients, decreased with increasing fractions of SCN3A-p.R1621Q iNeurons. This reduction was more pronounced during the middle developmental period (DIV 23), with significant decreases observed in the 7.5%, 25%, 37.5%, and 50% VAF groups compared with the control group (0%). At the later time point (DIV 30), significant reductions in median IEI were observed only in the 12.5% and 50% groups (Figure 5B). Together, the increased Ca²⁺ transient frequency and shortened median IEI indicate that increasing variant burden is associated with more frequent spontaneous neuronal activity, with effects that vary across developmental stages. Therefore, increasing variant burden was associated with more frequent Ca^2+^ transients, suggesting a fraction-dependent alteration in the dynamics of spontaneous neuronal activity.

To determine whether these fraction-dependent changes could be explained by differences in the number of neurons, we quantified the active cell number, defined as cells exhibiting at least one detectable Ca^2+^ event during the recording. The numbers of active cells were comparable across the 6 variant-fraction groups at both DIV 23 and DIV 30 (Figure S5A), indicating that the increased Ca^2+^ event frequency was not attributable to differences in the number of active neurons. Additionally, network burst rates did not differ significantly across groups (Figure S5A).

We also performed morphological analysis at an early developmental stage (DIV 12) to assess the effects of increasing variant fractions on neuronal morphology. Although cell-body cluster area increased in several variant-containing groups, cell-body cluster density and neurite length remained comparable across groups (Figure S3B). Together, these findings demonstrate that increasing SCN3A-p.R1621Q burden alters spontaneous Ca^2+^ activity in a fraction- and development-dependent manner, without significant differences in the number of active cells or the frequency of network bursts.

### LDA reveals a SCN3A-p.R1621Q variant fraction-dependent calcium activity phenotype

To determine whether the combined Ca^2+^ activity showed an overall SCN3A-p.R1621Q-associated disease phenotype, we performed LDA using an endpoint-anchored approach similar to that applied to the MEA dataset. Multiple Ca^2+^ activity features were integrated and projected onto a single discriminant axis that maximized separation between the 0% and 50% SCN3A-p.R1621Q groups (Figure 5C). The variant-fraction groups were then projected onto this held-out control-to-disease axis to assess how increasing variant burden shifted the Ca^2+^ activity phenotype.

During the middle developmental period (DIV 23), the 50% SCN3A-p.R1621Q group showed a clear rightward shift in LDA score relative to the control group (0%), indicating a distinct multiparametric Ca^2+^ activity phenotype. The 25% and 37.5% SCN3A-p.R1621Q groups also exhibited significantly increased LDA scores relative to control, whereas the 12.5% group showed a more intermediate distribution (Figure 5C). Overall, increasing variant burden progressively shifted the Ca^2+^ phenotype toward the disease-like end of the LDA axis. In contrast, differences among the variant-fraction groups became substantially less pronounced during the late developmental period (DIV 30). The 7.5%, 12.5%, and 25% SCN3A-p.R1621Q groups largely overlapped with the control group (0%), whereas the 37.5% group showed a modest shift toward the disease-like phenotype. Only the 50% SCN3A-p.R1621Q group remained significantly separated from the control group (0%, Figure 5C). Together, these findings demonstrate that SCN3A-p.R1621Q produces fraction- and development-dependent alterations in spontaneous neuronal activity. Increasing variant fractions produced detectable shifts in the multiparametric Ca²⁺ activity phenotype at DIV 23, whereas these differences became less pronounced at DIV 30. These results further indicate that the functional consequences of SCN3A-p.R1621Q mosaicism are dynamic across neuronal development.

## DISCUSSION

In this study, we identify a GoF phenotype in MCD-associated *SCN3A* variant iNeurons, and investigated how VAF, used here as a practical proxy for mosaic burden, relates to the pathogenic effects. By comparing two unrelated individuals carrying the same SCN3A-p.R1621Q variant (one mosaic, one germline), we observed an allele burden genotype-phenotype relationship. The mosaic case exhibited Perisylvian restricted PMG and mild impairment, while the germline case showed extensive PMG and more significant neurodevelopmental impairment, consistent with prior genotype–phenotype patterns across other mosaic diseases^10–12^. Mechanistically, patch clamp studies from patient-derived neurons demonstrated a GoF phenotype of increased persistent Na^+^ current and evoked excitability. Furthermore, *in vitro* manipulation of variant-containing neurons to control neuron ratios revealed allele fraction-dependent changes in neuronal activity, as low as 12.5-25% VAFs (7.5% for some features). Therefore, consistent with previous studies of low variant burden somatic mTOR mosaicism that can disrupt brain function with spectrum of severity^1,4,31^, we also observe a low SCN3A-p.R1621Q variant burden of ∼17% (human case) and 12.5% (*in vitro)* was sufficient to disrupt circuits. Together, these data place *SCN3A* mosaicism within a broader framework of allele fraction–dependent neurodevelopmental channelopathy, where partial cellular involvement can be sufficient to produce observable circuit dysfunction.

The SCN3A-p.R1621Q variant has been previously characterized in HEK293T cells as a mild GoF variant^12^. While HEK cell expression systems are key for rapid biophysical characterization of ion channel variants, iPSC-derived iNeurons enable the assessment of endogenous Na⁺ currents with complete protein co-expression network in human neurons^25^. Here, we saw increased peak Na⁺ current density, a hyperpolarizing shift in voltage-dependent channel activation, and increased persistent Na⁺ current, demonstrating that SCN3A-p.R1621Q exhibits a significant GoF phenotype in human excitatory iNeurons. Our findings further demonstrate that SCN3A-targeting ASO treatment may represent a potential therapeutic strategy. In SCN3A-p.R1621Q iNeurons, ASO treatment partially rescued the hyperexcitable phenotype, reducing excessive high-frequency firing and shifting the AP threshold toward control levels. Given the high expression of *SCN3A* during early brain development and its subsequent developmental downregulation, these findings raise the possibility that therapeutic modulation of aberrant *SCN3A* activity may be particularly relevant during an early developmental window, before persistent alterations in neuronal and cortical circuit development are established. Although the optimal timing and *in vivo* efficacy remain to be determined, our results support further investigation of early SCN3A-targeting intervention for *SCN3A* GoF-associated neurodevelopmental disorders.

To explore the potential structural basis of these functional alterations, we examined the p.R1621Q substitution within the DIV-S4 voltage sensor of Na_V_1.3, where conserved positively charged residues contribute to voltage sensing, channel gating and fast inactivation. Structural modeling revealed only modest local backbone rearrangement within the surrounding S4 helix (residues 1617∼1637, Cα RMSD = 0.50 Å), but predicted changes in local side-chain interactions and electrostatic potential following the replacement of positively charged arginine with neutral glutamine (Figure S8). These findings suggest that p.R1621Q may affect voltage-sensor function primarily through altered side-chain interactions and local electrostatics rather than large-scale structural rearrangement. Such changes could modify voltage-sensor interactions and their coupling to channel gating, potentially contributing to the hyperpolarizing shift in activation and increased persistent Na⁺ current observed in SCN3A-p.R1621Q iNeurons. Although these structural predictions do not directly establish the underlying gating mechanism, they provide a plausible structural framework consistent with our functional findings and previous heterologous expression studies, identifying SCN3A-p.R1621Q as a GoF variant^12^. More broadly, these findings may offer structural insights into the functional consequences of other pathogenic *SCN3A* variants affecting transmembrane regions involved in voltage sensing and channel gating^32^.

Historically, neurological diseases were assumed to arise primarily from inherited or *de novo* germline variants that are uniformly present across an individual’s cells. However, mosaic variants are increasingly recognized as a missing piece in the diagnosis of diverse neurodevelopmental disorders, including epilepsy and autism^33,34^. Next-generation sequencing (NGS) technologies have enabled the detection of low-level mosaic variants, establishing connections between VAF and phenotypic severity^35^, with VAFs as low as approximately 7% reported in mild cortical malformations^36^. Large-scale sequencing studies have demonstrated that pathogenic mosaic variants are common in MCD-associated neurodevelopmental genes, highlighting the importance of VAF assessment for variant interpretation and genotype-phenotype correlation^7,34,37,38^. For example, mosaic *SLC35A2* variants have been identified in mild MCDs (such as mild MCD with oligodendroglia hyperplasia in epilepsy and in intractable neocortical epilepsy), with the burden and distribution of mosaic variants in brain tissue associated with clinical and electrophysiological phenotypes^35,36,39^. Similarly, brain malformations associated with mosaic variants in developmental signaling pathways further illustrate the clinically relevant range of VAFs in focal cortical dysplasia and related lesions^40,41^. Mosaic disease phenotypes arising through other mechanisms, including affected males with mosaic variants in the X-linked epilepsy gene *PCDH19*, further demonstrate that relatively low-level mosaicism can be sufficient to produce overt disease^42^. These studies support the concept that mosaicism is not simply “present or absent,” but is better understood as a quantitative, tissue- and lineage-dependent driver of phenotype.

A complementary dimension to understanding mosaic burden and disease severity is parental mosaicism, where a parent carries a pathogenic variant in only a subset of cells (including germ) and can transmit it to offspring. Parental mosaicism has been implicated in various neurodevelopmental conditions^34,43,44^, most relevant is Dravet syndrome, where amplicon resequencing revealed parental mosaicism in approximately 10% of *SCN1A* variants initially classified as *de novo*^45^. Notably, among parents with *SCN1A* mosaicism, symptomatic carriers tended to have significantly higher VAFs than asymptomatic carriers^45^. Broader cohorts similarly indicate that parental mosaicism across VGSC genes contributes to developmental and epileptic encephalopathies^44,45^. Specifically, parental mosaicism across *SCN1A*, *SCN2A*, and *SCN8A* has been identified, with allele fractions ranging from 0.8% to 29%, and the parent with the highest mosaic fraction exhibited epilepsy^43^. Our findings extend this framework to *SCN3A*. The approximately 17% VAF identified in the mosaic individual falls within the range of relatively low variant burdens (12.5-25% VAF) observed in our *in vitro* mixing experiments. Although VAF measured in patient cannot be directly equated with the experimentally controlled fraction of variant neurons in culture, the convergence of the clinical and *in vitro* observations suggests that a relatively low *SCN3A* variant burden may be sufficient to alter developing neuronal circuits properties. This may explain why a mosaic individual can develop a spatially restricted cortical malformation despite carrying the pathogenic variant in only a subset of cells, whereas germline heterozygosity is associated with a more severe phenotype.

Our results also reinforce that ion channel function is integral to prenatal cortical development and mild GoF perturbations, even when confined to a subset of cells (low VAF), can meaningfully alter neocortical activity patterning. Sodium channel activity contributes to neurodevelopmental processes, including progenitor output, neuronal excitability, migration, and cortical organization, and disruption of these processes can contribute to PMG and related MCDs^4,10,22^. Most critical, *SCN3A* GoF variants may have population-level consequences potentially compatible with non-cell-autonomous effects, although direct effects on neighboring healthy neurons remain to be demonstrated^10^. Mosaic variants arising in neural progenitors may be especially impactful because clonal expansion can increase the number of affected daughter cells within spatially restricted regions, providing a potential mechanistic route to focal or regional malformations^46^. In this study, even a relatively low VAF may underestimate the functional impact of a *SCN3A* variant if affected cells are concentrated within a developmentally important lineage or cortical region MCDs. Thus, the effects of *SCN3A* mosaicism are likely determined by VAF, developmental timing, cellular identity, and spatial distribution rather than by VAF alone.

The ability to model allele burden-dependent effects in human neuronal systems, including standardized iPSC resources and rapid neuronal induction paradigms, creates a tractable experimental bridge between patient genetics and circuit-level physiology^47,48^. Our results demonstrate that this approach can quantify allele burden-dependent changes in neuronal dysfunction that would be difficult to infer from clinical observations alone, or previous *in vivo* models of mosaic *SCN3A*^10^. More broadly, defining how pathogenic effects scale with variant burden in prenatal channelopathies may inform future therapeutic strategies targeting early developmental windows, complementing emerging efforts to translate mechanistic ion-channel biology into targeted interventions^20^. This also motivates deeper electrophysiologic dissection of how altered intrinsic excitability and afterhyperpolarization-linked dynamics scale from individual neurons to neuronal networks^28^. However, the observed patient VAF represents an estimate of variant allele burden from the blood and does not directly specify the fraction, identity, or spatial distribution of affected cells within the developing brain. In addition, NGN2-induced excitatory neuronal cultures provide a tractable system for investigating cellular and network consequences of *SCN3A* dysfunction but do not reproduce the cellular diversity, spatial organization, or developmental trajectories of the prenatal cortex. Future studies using complementary developmental models will therefore be important for determining how developmental timing and cell lineage interact with allele burden to produce region-specific cortical abnormalities.

For the mosaic *in vitro* cultures, we selected the field-established PGP1 control line to provide a consistent neuronal background for testing how increasing proportions of SCN3A-p.R1621Q neurons alter population activity in cultures containing unrelated, unaffected neurons. This design addresses whether the variant-associated phenotype remains detectable when patient-derived neurons constitute only a subset of an otherwise control population. The observed GoF effects of p.R1621Q, together with the modulation of excitability by SCN3A-targeting ASO treatment, support a contribution of *SCN3A* dysfunction to the neuronal phenotype. Nevertheless, these findings do not fully exclude contributions from other genetic-background differences. CRISPR-corrected isogenic comparisons would therefore provide complementary evidence for variant-specific effects in a single genetic background, whereas the PGP1 mixing experiments establish how neuronal activity changes as patient-derived neurons are introduced into a standardized, unrelated control background. Future studies combining isogenic mixtures with additional control lines (e.g. KOLF2.1J) will help further the generalizability of mosaic effects and whether variant-bearing neurons alter the activity of neighboring unaffected neurons across individual lines.

## METHODS

### Human subjects

This study was conducted according to research protocols approved by the institutional review boards of Boston Children’s Hospital and Northwestern University. Biological samples, clinical, radiographical and genetic data were collected for research purposes following provision of written informed consent and examined by study neurologists, radiologists and genetic counselors. Polymicrogyria was characterized by review of brain MRI using criteria described previously^4,49^. Trio whole exome sequencing for Case A was performed on a research basis as described previously^23^, and Sanger validation conducted on the same blood derived DNA according to standard methods. Trio whole exome sequencing for Case B was performed clinically, and their peripheral blood mononuclear cells were used for generation of iPS cell lines. See Supplemental data for additional phenotypic, radiographic and genomic information.

### Generation of induced pluripotent stem cells

Briefly, cryopreserved peripheral blood mononuclear cells (PBMCs) were thawed, and the erythroblast population was expanded for 9 days in StemSpan SFEM II medium supplemented with Erythroid Expansion Supplement (STEMCELL Technologies; Cat 09605 and 02692). On day 9, 100,000 cells were transduced using the CytoTune™-iPS 2.0 Sendai Reprogramming Kit (Thermo Fisher Scientific) according to the manufacturer’s instructions. 4 days after transduction, the cells were transferred to 10-cm plates containing irradiated mouse embryonic fibroblasts (MEFs) in DMEM/F12 supplemented with 20% knockout serum replacement (KO-SR), 0.1 mM non-essential amino acids (NEAA), 2 mM L-glutamine, 1× β-mercaptoethanol, and 10 ng/mL basic fibroblast growth factor (bFGF). 3 weeks later, individual iPSC colonies were manually picked and expanded on Cultrex (Bio-Techne; Cat# 3434-005-02) in mTeSR Plus medium (STEMCELL Technologies; Cat# 05825)^50^. 2 independent iPSC clones derived from the same donor were used in this study as biological replicates.

Pluripotency was assessed by quantifying endogenous self-renewal transcripts (OCT4, SOX2, NANOG, hTERT, and DNMT3B) using qRT-PCR. Protein-level expression of OCT4, NANOG, SSEA4, and TRA-1-60 was confirmed by immunocytochemistry^50^. Functional pluripotency was further evaluated via embryoid body differentiation for 2 weeks, followed by qRT-PCR analysis of lineage-associated markers representing endoderm, ectoderm, and mesoderm. Cytogenetic integrity was verified by G-banding (WiCell) for all 2 clones. BCL2L1 copy number was measured by droplet digital PCR (ddPCR), confirming 2 copies for all 2 clones. Cultures tested negative for mycoplasma (Lonza MycoAlert kit).

### Human-derived induced pluripotent stem cell lines with SCN3A-p.R1621Q

Patient iPSCs were derived from isolated PBMCs of Case B and reprogrammed via Sendai virus with a normal karyotype. iPSC colonies were maintained in mTESR1 plus media (Stem Cell Technologies) on Geltrex (Thermo Fisher)-coated plates and passaged every 5–7 days, and the media was changed every other day. The iPSCs were tested as mycoplasma negative. Pluripotency was confirmed with qRT-PCR, and markers OCT4, NANOG, and TRA1-60 were detected using immunocytochemistry. Publicly available iPSC line (Personal Genome Project cell line 1, PGP1^47^) reprogrammed with Sendai virus was used for wild-type comparisons.

### Neurogenin 2 (NGN2) differentiation of hiPSCs into iNeurons

As previously described, cortical neurons were differentiated via lentiviral transduction of two vectors, TetO-mNgn2-T2A-PuroR and Ubiq-rtTA, followed by doxycycline (2 µg/mL) induction and neural induction by adding SMAD inhibitors 10 µM SB431542 (Stem Cell Technologies 1001051), 2 µM XAV939 (Tocris 374810) and 100 nM LDN 193189 (Tocris 605310). NGN2 positive cells were selected using puromycin (1 µg/mL, Sigma Aldrich P8833). Differentiated neurons were plated onto laminin-treated coverslips (10 µg/mL) at 250k cells/well in 4-well plates and maintained in Neurobasal A media (Gibco 10888022), B27 (50X, Gibco 17504044), N2 (100X, Gibco 17502048), GlutaMax (100X, Gibco 35050061), and MEM Non-Essential Amino Acids (NEAA, 100X, Gibco 11140050) supplemented with 1:1,000 BDNF (10 µg/mL Millipore), 1:100 laminin (1 mg/mLGibco) and 2% FBS at each media change^48^. Half-media changes were performed every 2–3 days. All experiments were repeated at least 3 times with independent differentiation batches of neurons, and the number of replicates is detailed after each experiment.

### Patch-clamp of iPSC-derived iNeurons

Patch-clamp recordings were performed on DIV 30-33, as previously described^20^. iNeurons were visualized using an upright Olympus BX51 microscope with epifluorescence. Current- and voltage-clamp data were recorded and analyzed with SutterPatch IPA (Sutter Instruments, Sunnyvale, CA). Glass pipettes were formed from borosilicate glass (3–5 MΩ) on a Sutter Puller. For voltage-clamp recordings on iNeurons, intracellular pipette-filling solution contained, in mM: 110 Cs-MetSO_4_, 10 HEPES, 4 CsCl, 10 Na-P-Creatine, 0.2 EGTA, 15 Tetraethylammonium chloride (TEA). The osmolarity was adjusted to 295 mOsm and the pH to 7.4 with CsOH. The internal solution also contained Alexa-Fluor 488 nm dye to visualize neuron morphology (1 µM, Thermo Fisher). The extracellular recording solution, artificial cerebral spinal fluid (ACSF), contained the following, in mM: 125 NaCl, 2.5 KCl, 2 CaCl_2_, 1 MgCl_2_, 1.25 NaH_2_PO_4_, 26 NaHCO_3_, 15 glucose, 1 Myo-inositol, 2 Na-pyruvate, 0.4 ascorbic acid, pH to 7.4 with NaOH, 300 mOsm. 1 mM 4-Aminopyridine (Tocris 504245) was additionally added to the ACSF during experiment. The ACSF solution was continuously oxygenated during experiments with 95% O_2_ and 5% CO_2_ to maintain a pH of 7.4. All chemicals were produced by Sigma-Aldrich. 500 ms voltage pulses beginning at -90 mV and ending at +50 mV (5 mV increments) were used to elicit Na^+^ currents from a holding potential of -80 mV. A single coverslip was not used for longer than 40 min. Electrode and cell capacitance compensation were performed before recording. Series resistance was partially compensated to minimize voltage errors. Recordings with series resistance > 20 MΩ were excluded from analysis.

Na^+^ current was converted to current density (pA/pF) by normalizing to cell capacitance. At each voltage step, peak Na^+^ current (I_Na_) was quantified as the transient inward peak current immediately following the onset of depolarization. Persistent Na^+^ current (I_NaP_) was quantified as the baseline-subtracted mean current measured within short time windows (5 ms) at approximately 100 ms and 500 ms after the onset of depolarization, representing early and late persistent Na⁺ currents, respectively. The persistent current fraction (I_NaP_/I_Na_, %) was calculated at selected potentials (e.g., -25 mV and -20 mV) by normalizing I_NaP_ to the corresponding peak Na⁺ current at each potential. For activation analysis, baseline-subtracted peak inward Na^+^ currents at each potential were plotted to generated current density-voltage (I-V) relationships. The rising phase of the I-V curve between −90 mV and 0 mV was fitted with a sigmoidal function. The half-activation voltage (V_1/2_, act) and slope factor were calculated from this fit. Na⁺ conductance was additionally calculated as G = I/(V – E_Na_), where E_Na_ is the Na⁺ reversal potential. Normalized conductance–voltage (G-V) relationships were fitted with a Boltzmann function. For steady-state inactivation (channel availability) analysis, a two-pulse voltage-clamp protocol was used. Following a series of 500 ms conditioning pulses at varying membrane potentials in 5 mV increments, a 100 ms test pulse to 0 mV was applied, after which the membrane potential was returned to −80 mV. The peak inward Na⁺ current elicited during each test pulse was measured and plotted against the corresponding conditioning potential. The data were also fitted with a sigmoidal function to determine the half-inactivation voltage (V_1/2_, inact) and slope factor.

For current-clamp recordings on iNeurons, the extracellular recording solution was the same ACSF described above, with a pH of 7.4 and an osmolarity of ∼300 mOsm. The intracellular pipette-filling solution contained, in mM: 120 K-gluconate, 10 Na-gluconate, 10 K-Hepes, 4 NaCl, 10 Na creatinine. The osmolarity was adjusted to 295 mOsm and the pH to 7.4 with KOH. To build input–output firing curves, iNeurons were injected with a wide range of currents from −10 to 180 pA in 10-pA increments to generate sustained depolarization and APs. Spike counts at each current step were measured and contributed to the determination of firing frequency (Hz), which was plotted as a function of injected current to obtain the input–output firing relationship. AP amplitude run-down was quantified as the change in amplitude between the first and last action potentials during repetitive firing. sAHP was quantified after a train of action potentials elicited by the current injection step that produced the maximum number of APs in each neuron, shown as the integrated voltage area relative to the RMP and is reported in V*s. More negative sAHP integral values indicate a greater post-burst hyperpolarization.

To study the first AP kinetics at rheobase in current-clamp, 40 ms current pulses increasing in 2-pA were injected into the iNeurons until the first AP was achieved. The first AP threshold was calculated by locating the point during depolarization where the first derivative of the voltage vs. time plot was minimized within a 10 ms window before the peak. AP amplitude was calculated as the potential difference between the threshold and the peak of the AP. The AP latency was defined as the time delay between the beginning of the current pulse and the time at which the AP threshold was reached. The AP upstroke slope was determined as the AP amplitude divided by the time from threshold crossing to the peak. The mAHP was defined as the potential difference between the AP threshold and the voltage minimum within a 10-200 ms window after the peak of the AP _28_. The mAHP was measured relative to the AP threshold and may therefore be influenced by differences in AP threshold between groups. The phase-plane plots (dV/dt vs V) were generated from the first AP to characterize intrinsic spike kinetics. The derivative of potential (dV/dt) was plotted against the corresponding membrane potential (V) over a window spanning 10 ms before and 20 ms after the AP peak.

### Antisense oligonucleotide design, production, and treatment

Gapmer ASOs designed to target *SCN3A* pre-mRNA (SCN3A-ASO), together with a negative control ASO (ASO-NC) with comparable chemistry, were synthesized by Creative Biolabs. The SCN3A-targeting ASO has a 5-10-5 gapmer design, with 5 2’-O-methoxyethyl (2’-O-MOE)-modified nucleotides flanking a central 10-nucleotide DNA gap (5’-ACACU-GGCTATAAGA-GAGAG-3’). The ASO-NC shared a similar 5-10-5 gapmer design and was not designed target any specific gene. As previously described^20^, for iNeurons, ASOs were delivered via gymnosis at 10 µM (free uptake after direct addition of ASOs to culture media) from DIV 20 to DIV 30, until patching experiments began. ASO incubation was maintained via half-media change every 3 days for 10 days.

### MEA recordings

48-well CytoView MEA plates (16 electrodes per well, Axion Biosystems 2000872) were coated with 0.1% Poly ethyleneimine (PEI, Sigma-Aldrich P3143) and 20 µg/mL laminin before use. Early post-mitotic iNeurons on DIV 6 were plated at 40000 neurons/well onto the MEA plates together with primary rat astrocytes at 20000 per well (ScienCell, R1800) in Neurobasal A medium supplemented with Glutamax, B27, N2, MEM NEAA, 10 ng/mL BDNF, 2 µg/mL doxycycline, 10 nM ROCK inhibitor (Stem Cell Technologies 72305), and 2% FBS. Half-medium changes were performed on the following day (DIV 7) and every other day using the same Neurobasal medium without ROCK inhibitor. MEA recordings were performed on half-medium change days from DIV 12 to DIV 32 (Monday/Wednesday/Friday) using the Maestro 1 768-channel amplifier (Axion Biosystems) and AxIS v2.5 software. Recordings lasted 5 minutes at 37 °C in 5% CO_2_. Signals were band-pass filtered (300–5000 Hz) using a Butterworth filter and digitized at 12.5 kHz/channel with a gain of 1200x. Spikes were detected using an adaptive threshold set to six times the root-mean-square (RMS) noise for each electrode. Electrodes recording ≥ 1 spike/min were considered active, and wells with fewer than 6 active electrodes on DIV 32 were excluded from future analysis. Because media changes can substantially influence neuronal firing during MEA recordings, as previously reported^29^, only recordings from feeding days were used for subsequent analyses to minimize potential confounding effects.

For mosaicism studies, in addition to control (PGP1) and variant (SCN3A-p.R1621Q) iNeuron cultures, mixed iNeuron cultures were also generated and analyzed using MEA. To control for line specific effects, PGP1 control line was used across mixing conditions and independent differentiations to maintain a consistent reference background. Because the patient-derived and control lines were non-isogenic, these experiments assessed the effects of increasing patient-derived neuronal contribution, encompassing both the *SCN3A* variant and other differences between the two genetic backgrounds. Control and variant iNeurons were combined at specific ratios (7.5%, 12.5%, 25%, and 37.5% VAF variant iNeurons) to assess how the proportion of variant-bearing neurons influences burst properties and spontaneous firing dynamics. The total number of cells per well was kept at 60000 and GFP^+^ (NGN2) cells were monitored on the Incucyte system with daily pictures throughout the experimental duration to ensure no change in cell numbers throughout. Therefore, the increasing proportion of variant-bearing iNeurons was accompanied by a corresponding decrease in control iNeurons.

For data analysis, the WMFR (total spikes/active electrodes/300 seconds) and inter-spike interval coefficient of variation (ISI CV; standard deviation/mean ISI) has been calculated for the short-timescale spike irregularity properties. Single-electrode bursts were detected using a Poisson surprise method with a surprise threshold minimum of 3. Additionally, 24 functional features were extracted using custom MATLAB scripts. More methodological details can be found in Simkin *et al*., 2025^29^.

To account for systematic batch effects from independent iPSC differentiations, within-batch feature scaling and scaled differencing were performed. Briefly, feature values for each control/variant iNeuron pair were normalized to the mean feature value of control iNeurons on the final day (DIV 32) and subsequently scaled to enable comparability across timepoints, differentiations, and cultures. All feature scaling steps were performed independently for each differentiation.

### Linear Discriminant analysis (LDA)

MEA phenotypes were constructed separately for Early (DIV 12-18), Middle (DIV 19-25), and late (DIV 26-32) development period, only genuine recordings were summarized using the median value of each electrophysiological features for wells containing at least 2 distinct observed recording days. To identify a robust multivariate feature set distinguishing the 0% control and 50% variant, Elastic-Net logistic regression was performed within a nested, Leave-one-plate-out cross-validation framework across nine plates. In each of the 9 outer folds, 8 plates were used for training, and 1 plate was held out for independent testing. Within 8 training plates, an inner leave-one-plate-out cross validation was performed, using 7 plates for training and 1 plate for validation. Elastic-Net regularization was chosen to provide sparse feature selection while accounting for correlation among electrophysiological features. Regularization strength (C = 0.1, 0.3, 1, 3, 10) and the relative contribution of L1 and L2 penalties (L1 ratio = 0.2, 0.5, 0.8) were optimized using inner cross-validation on training plates. Selection frequency was defined as proportion of inner resamples in which a feature received a nonzero coefficient. Features selected in over 50% of resamples were retained, followed by removal of highly correlated features (|rho| ≥ 0.90).

All preprocessing, hyperparameter tuning, and feature selection were performed using training data only. After identifying the robust feature set, we then conduct a LDA over these retained multivariate phenotype features to find the linear projection that maximizes group separability, with configuration (solver = “lsqr”, shrinkage = “auto”) with equal endpoint-class priors. Model performance was evaluated using ROC-AUC as the primary metric, with balanced accuracy and macro-F1 as secondary metrics. Performance was summarized across outer leave-one-plate-out folds using the mean ± standard deviation and pooled out-of-fold ROC-AUC was additionally calculated from predictions across all held-out plates. The fitted LDA model was applied to all wells on the held-out plate to generate cross-fitted phenotype scores, including intermediate variant-burden groups that were not used for model training. Scores were oriented and normalized using the corresponding training-fold 0% and 50% endpoint means, such that values near 0 and 1 represented control-like and 50%-variant like phenotype, respectively. This approach was adapted from James J. Fink, *et al*, 2024^30^.

### Calcium imaging recording

Rat astrocytes were seeded on the PDL/laminin (10 µg/mL) pre-coated 96 well plates at a density of 4,000 cells per well. 3 days later, 40,000 early developed iNeurons (DIV 5) were plated onto the astrocyte monolayer in phenol red-free Neurobasal A medium supplemented with Glutamax, B27, N2, MEM NEAA, 10 ng/mL BDNF, 2 µg/mL doxycycline, 10 nM ROCK inhibitor, and 2% FBS. A half-medium change was performed the next day using the same medium without ROCK inhibitor. On DIV 7, iNeurons were infected with lentiviruses expressing GCaMP8f under the control of the human synapsin-1 promoter at a multiplicity of infection (MOI) of 0.5, and cells were incubated with the virus for 48h. After infection, half-medium changes were performed every other day until finishing. Ca^2+^-imaging experiments were performed at DIV 23 and DIV 30.

For mosaicism studies, in addition to pure control (PGP1) and variant (SCN3A-p.R1621Q) iNeuron cultures, mixed iNeuron cultures were also generated and analyzed. Control and variant iNeurons were combined at defined ratios (7.5%, 12.5%, 25%, and 37.5% VAF) to assess how the proportion of variant-bearing iNeurons influences neuron activity. The total number of cells per well was kept at 40,000. Therefore, the increasing proportion of variant-bearing iNeurons was accompanied by a corresponding decrease in control iNeurons.

Ca^2+^-imaging acquisition was performed on ImageXpress High-Content Imaging System (Molecular Devices) with the FITC (488 nm) widefield excitation. GCaMP8f fluorescence was recorded for 120 s at a frame rate of 10 Hz, at 37 °C under 5% CO_2_ condition (illumination power <10%, exposure time = 100 ms). A total of 1,200 time-lapse images were acquired at a 1 x digital zoom using a 10x objective. Long-term imaging may cause photobleaching and phototoxicity. Each well in 96-well plate, 1 field was imaged and a minimal of 6 wells were recorded for each biological group in one independent differentiation batches. Time-lapse imaging was performed in selected field of view (FOV) containing confluent neuron populations with minimal overlapping soma.

Time-lapse image files were exported directly in .tiff format using ImageXpress software. Regions of interest (ROIs) were defined and selected using custom scripts within ImageXpress analysis software. Raw Ca^2+^ intensity values were extracted for each ROI as the mean GCaMP fluorescence intensity, and these values were used for all further analyses. The traces of the GCaMP8f fluorescence intensity per ROI over time were generated. To correct photobleaching, the baseline fluorescence level (F_0_) was estimated by fitting an exponential baseline to the median fluorescence across all ROIs. The Ca^2+^ signal intensity of each ROI was then normalized by calculating △F/F_0_ as the ratio of the increase in fluorescence (△F) to the baseline (F_0_) (Figure 5A). Single-neuron and network-level Ca^2+^ activity were quantified using home-written Python scripts and open-access scripts described previously^51^.

Ca²⁺ imaging data were analyzed separately for DIV 23 and DIV 30. Supervised phenotype-model development was restricted to wells from the two-endpoint group: 0% and 50% SCN3A-p.R1621Q variant neurons. This provided 110 endpoint wells at DIV 23 (53 control and 57 variant) from 10 plates and 5 independent differentiations, and 64 endpoint wells at DIV 30 (31 control and 33 variant) from 6 plates and 5 independent differentiations. Wells from the intermediate 7.5%, 12.5%, 25%, 37.5% burden groups were excluded from all supervised model development.

To maintain consistency with the MEA analysis, the same nested leave-one-plate-out Elastic-Net/LDA framework was applied. Briefly, generalization was evaluated using leave-one-plate-out cross validation. Within each outer-training fold, highly correlated features were removed using an absolute Spearman correlation threshold of |rho| > 0.90, missing values were median-imputed, and features were robustly scaled using the training-set median and interquartile range to reduce the effects of outliers. All the configurations remained consistent with MEA analysis.

LDA scores were oriented and linearly anchored as that the mean outer-training control score was 0% and the mean 50% variant score was 1. Intermedia groups were then projected using the outer-fold model in which their plate had been held out, allowing assessment of whether the endpoint-defined phenotype axis generalized across plates and varied with variant burden.

### Fluorescent immunohistochemistry

Following established methods^20^, iNeurons were assessed by immunocytochemistry to verify cellular identity and overall marker distribution. Cells were fixed in 4% paraformaldehyde (PFA) at 4 °C, rinsed with PBS, and incubated in blocking/permeabilization buffer (10% BSA in PBS supplemented with donkey serum and 0.3% Triton X-100) to reduce non-specific signal. Primary antibodies were prepared in antibody dilution buffer (10% BSA in PBS with 0.1% Triton X-100) and applied overnight at 4 °C.

After PBS washes, samples were incubated with fluorophore-conjugated secondary antibodies (1:500) for 1 h at room temperature, followed by 3 PBS washes. Nuclei were counterstained with DAPI (Thermo Fisher Scientific) during the final wash. Coverslips were mounted on SuperFrost Plus charged slides (Fisher Scientific). Fluorescence images were acquired on either an Axio Imager M2 (Zeiss) or a Nikon S10 microscope using a 40× objective. Images were processed and quantified in ImageJ.

## STATISTICAL ANALYSIS

Statistical analyses were performed using GraphPad Prism and, where indicated, MATLAB and/or R. The specific test applied to each dataset is provided in the corresponding figure legend. When assumptions of normality were considered, parametric or nonparametric approaches were used as appropriate, including two-way ANOVA with Tukey’s multiple-comparisons procedure or Kruskal–Wallis testing with Dunn’s multiple comparisons, with adjustments for multiple testing. For pairwise comparisons, two-tailed unpaired t-tests with Welch’s correction were used when applicable. Statistical significance was defined as *p* < 0.05. In figures, * denotes *p* < 0.05 unless otherwise specified. Bar plots display mean ± SEM. Boxplots show the median and interquartile range (IQR). Unless otherwise noted, tabulated values are also reported as mean ± SEM.

## Data Availability

All data produced in the present work are contained in the manuscript

## Graphics

Graphics prepared in Adobe Illustrator and using BioRender software.

## Code Availability

See Richard Smith Lab GitHub for Analysis code or access to data. https://github.com/Smith-Lab-Neuro

## Acknowledgements

We are grateful to the families for participating in this research and to their referring clinicians. We thank Abbe Lai, Rebecca C. Yeh and Brian Chhouk for genetic analysis and Sanger sequencing. We thank Dina Simkin, Alfred L. George, and Syed A. Wafa for MEA project feedback and support with MEA data analysis. Northwestern GetiN core for lentiviral prep. This work was partially supported by R01NS140046, and DP2NS148744 (R.S.S.).

## Author contributions

R.S.S., and D.Z. contributed to experimental design, performing, and the writing of manuscript. D.Z. performed NGN2-induced neuronal differentiation. D.Z performed whole-cell patch-clamp recordings. R.S.S., D.Z., and S.R.G. performed electrophysiology data analysis. R.H. contributed to patch-clamp experimental planning and data analysis. D.Z. performed MEA experiments and data analysis. Q.C., and X.H. supported to cell culture. D.Z. performed calcium imaging experiments. R.H. contributed to the analysis of high-throughput experiments. X.H. performed LDA. M.C.B. contributed to genetic characterization of iPSC lines. D.Z. performed ASO treatment experiments. C.C. performed structural modeling. D.Z., and Q.C performed IHC experiments and morphological analysis. D.Z. and Q.C. performed ASO-mediated knockdown experiments and qRT-PCR analysis. E.Y., and J.E.N. conducted clinical and radiographic data assessments. All authors read and edited the manuscript.

