## Supplement for "Sodium channel mosaicism links variant burden to cortical malformation, network dysfunction, and antisense oligonucleotide rescue"

[*]Correspondence should be addressed to: richard.smith@northwestern.edu



#### ABSTRACT

Prenatal channelopathies are severe disorders caused by abnormal ion channel function in developing tissues associated with germline heterozygous variants. Here we evaluate how the variant allele fraction (VAF) of a pathogenic variant correlates with disease severity in a brain malformation (MCDs) associated gene *SCN3A*. We find that a gain-of-function ion-channel pathology in only a subset of cells may be sufficient to trigger MCDs with a spectrum of severity. We identify two unrelated individuals with the same *de novo* p.R1621Q mutation in *SCN3A*, one mosaic and one germline. The individual with a mosaic variant (~17% VAF) presented with bilateral Perisylvian polymicrogyria (PMG). The individual with a germline variant (50% VAF) displayed bilateral diffuse PMG. Patch clamp analysis of iNeurons derived from iPSCs containing *SCN3A*-p.R1621Q demonstrated increased persistent sodium current and neuronal excitability, which can be partially recovered with a novel antisense oligonucleotide. *In vitro* mosaicism modeling demonstrated 12.5–25% allele fraction of variant neurons was sufficient to disrupt neural circuits. These findings link mosaicism with neuronal network dysfunction and phenotypic variability of prenatal channelopathies.



**Keywords:** Cortical Development, Somatic Variant, Mosaicism, Polymicrogyria (PMG), SCN3A, Nav1.3, Voltage-Gated Sodium Channel (VGSC), antisense oligonucleotide, outer radial glia, Induced pluripotent stem cell

#### Voltage-clamp recordings of $K^+$ currents

For whole-cell voltage-clamp recordings of $K^+$ currents in iNeurons, the intracellular pipette-filling solution contained, in mM: 120 K-gluconate, 10 Na-gluconate, 10 K-Hepes, 4 NaCl, 10 Na creatinine. The osmolarity was adjusted to 295 mOsm and the pH to 7.4 with KOH. The internal solution also contained Alexa-Fluor 488 (1 µM) to visualize neuron morphology. The extracellular recording solution was the same ACSF described early, with an osmolarity of ~300 mOsm. The ACSF solution was continuously oxygenated during experiments with 95% $O_2$ and 5% $CO_2$ to maintain a pH of 7.4.

To elicit voltage-dependent outward currents, 500 ms voltage pulses beginning at -90 mV and ending at +60 mV (5 mV increments) were used from a holding potential of -80 mV. Each coverslip was not used for longer than 40 min. Pipette and cell capacitance compensation were performed before recording. Series resistance was partially compensated to minimize voltage errors. Recordings with series resistance > 20 MΩ were excluded from analysis.

Steady-state outward $K^+$ current ($I_K$) was quantified as the baseline-subtracted mean current measured during the final 5 ms of each depolarizing pulse. Current-voltage relationships were generated by plotting current amplitudes against the corresponding membrane potentials. Current densities (pA/pF) were calculated by normalizing current amplitudes to cell capacitance.

#### RNA isolation, cDNA synthesis, qRT-PCR

ASO-mediated knockdown experiments were performed in SH-SY5Y cells. Cells were seeded in 6-well plates at a density of 400,000 cells per well in 2 mL of growth medium and cultured to approximately 30% confluence at the time of transfection. Cells were transfected with ASOs using Lipofectamine 3000 (Invitrogen). Briefly, ASOs (100 pmol) and Lipofectamine 3000 (7.5 µL per well) were prepared in serum-free Opti-MEM medium (Gibco), and transfection complexes were formed according to the manufacturer's instructions. The complexes were added to the cells, and the plates were gently agitated to ensure even distribution. Cells were subsequently incubated under standard culture conditions (37°C, 5% $CO_2$).

Total RNA was isolated from SH-SY5Y cells 48 h after transfection using the RNeasy Plus Mini Kit (Qiagen), according to the manufacturer's instructions. RNA concentration and purity were assessed using a Synergy LX microplate reader equipped with a Take3 plate. Complementary DNA (cDNA) was synthesized from 1 µg of total RNA using TaqMan Reverse Transcription Reagents (Applied Biosystems), according to the manufacturer's instructions. Quantitative real-time PCR (qRT-PCR) was performed using SYBR Green Master Mix (Applied Biosystems) with gene-specific forward and reverse primers in MicroAmp EnduraPlate Optical 96-Well Plates (Applied Biosystems). Amplification was performed using the QuantStudio 6 Pro Real-Time PCR System (Applied Biosystems).

The mRNA expression levels of SCN1A, SCN2A, SCN3A and SCN8A mRNA was assessed using GAPDH as the endogenous reference gene. Ct values were normalized to GAPDH (ΔCt = Ct_target − Ct_GAPDH). Relative mRNA expression levels were calculated using the 2^−ΔΔCt method, with the ASO-NC group serving as the calibrator. All primers were purchased from Thermo Fisher Scientific. The primer sequences were as follows: SCN1A: forward: 5′-GGACTGTATGGAGGTTGCTGGT-3′; reverse: 5′-GCAAGGTTGTCTGCACTAAATGAG-3′. SCN2A: forward: 5′-CTAGCCTCACTGTGACAGTACC-3′; reverse: 5′-TCAACCGTGCTGCCTTCAGATG-3′. SCN3A: forward: 5′-TTCAGTTTCAGAGGTCGGGC-3′; reverse: 5′-TTCTGTGGTGGTGCCGTTAC-3′. SCN8A: forward: 5′-GGATTGAGACCATGTGGGACTG-3′; reverse: 5′-ATCTGTGGCAGCCAGGTTGTCT-3′.

#### Cell density and neuron growth analysis

NGN2-induced neurons (40,000 cells/well) and rat astrocytes (20,000 cells/well) were co-plated into 48-well MEA plates at DIV 6. After 24 h of recovery (DIV 7), the density of green, fluorescent cells (cells/$mm^2$) was quantified using the Incucyte SX5 Live-Cell Analysis System.

Neuronal morphological properties, including neurite length and branching, were assessed at DIV 12 using the Incucyte SX5 neurite analysis software. Sholl analysis was performed at DIV 30 using ImageJ software to assess neurite branching complexity by quantifying the number of neurite intersections with concentric circles centered on the neuronal soma at increasing radial distances. Maximum neurite length within the image field was measured separately using ImageJ.

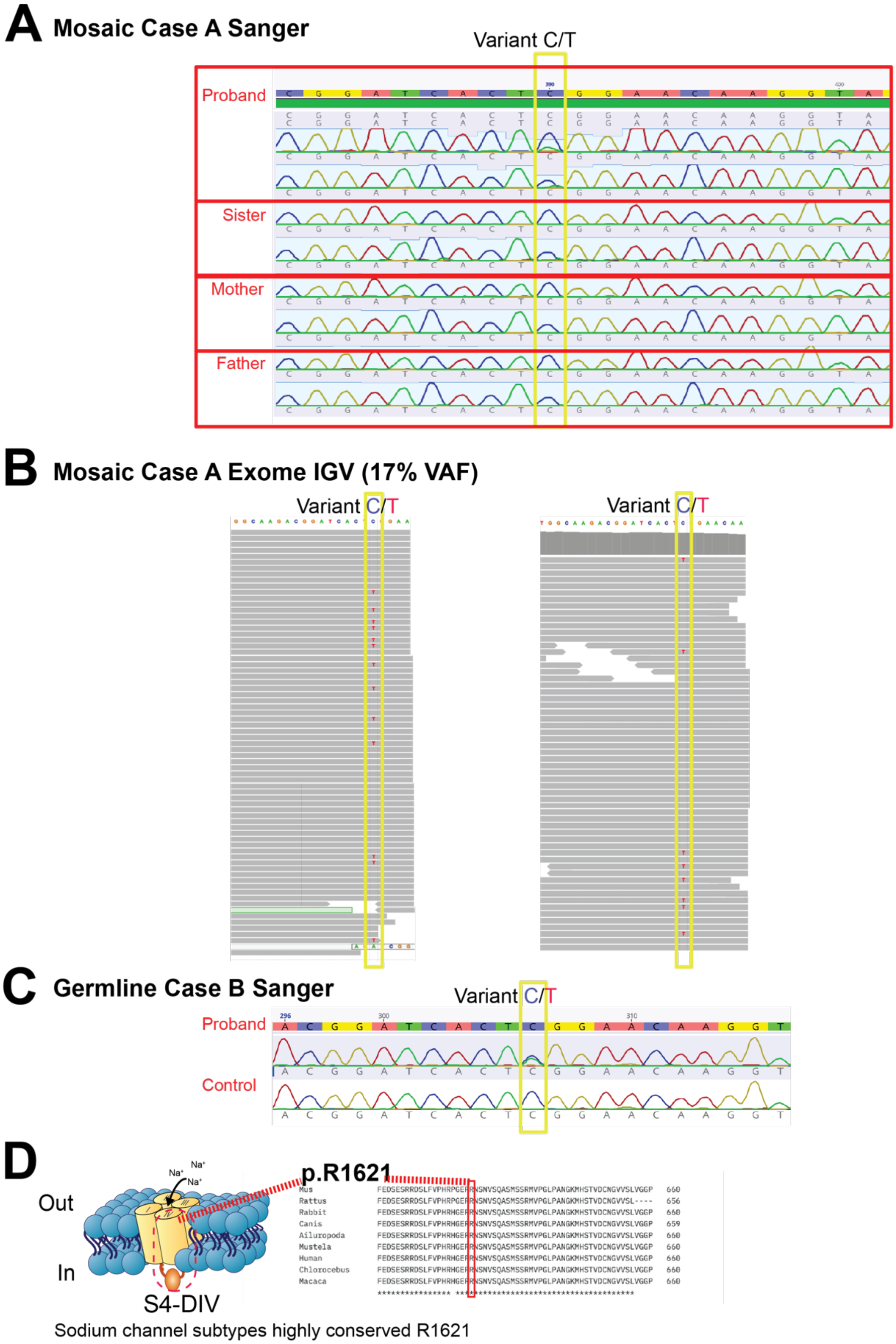


A Mosaic Case A Sanger
Variant C/T
390 400
Proband
C G G A T C A C T C G G A A C A A G G T A
C G G A T C A C T C G G A A C A A G G T A
C G G A T C A C T C G G A A C A A G G T A
C G G A T C A C T C G G A A C A A G G T A
C G G A T C A C T C G G A A C A A G G T A
Sister
C G G A T C A C T C G G A A C A A G G T A
C G G A T C A C T C G G A A C A A G G T A
Mother
C G G A T C A C T C G G A A C A A G G T A
C G G A T C A C T C G G A A C A A G G T A
Father
C G G A T C A C T C G G A A C A A G G T A
C G G A T C A C T C G G A A C A A G G T A
B Mosaic Case A Exome IGV (17% VAF)
Variant C/T
G G C A A G A C G G A T C A C T C G G A A
Variant C/T
T G G C A A G A C G G A T C A C T C G A A C A A
C Germline Case B Sanger
Variant C/T
296 300 310
Proband
A C G G A T C A C T C G G A A C A A G G T
A C G G A T C A C T C G G A A C A A G G T
Control
A C G G A T C A C T C G G A A C A A G G T
D
Out
In
$Na^+$
$Na^+$
$Na^+$
I
III
IV
S4-DIV
p.R1621
Mus FEDSESRRDSLFVPHRPGERRNSNVSQASMSSRMVPGLPANGKMHSTVDCNGVVSLVGGP 660
Rattus FEDSESRRDSLFVPHRPGERRNSNVSQASMSSRMVPGLPANGKMHSTVDCNGVVSL---- 656
Rabbit FEDSESRRDSLFVPHRHGERRNSNVSQASMSSRMVPGLPANGKMHSTVDCNGVVSLVGGP 660
Canis FEDSESRRDSLFVPHRHGERRNSNVSQASMSSRMVPGLPANGKMHSTVDCNGVVSLVGGP 659
Ailuropoda FEDSESRRDSLFVPHRHGERRNSNVSQASMSSRMVPGLPANGKMHSTVDCNGVVSLVGGP 660
Mustela FEDSESRRDSLFVPHRHGERRNSNVSQASMSSRMVPGLPANGKMHSTVDCNGVVSLVGGP 660
Human FEDSESRRDSLFVPHRHGERRNSNVSQASMSSRMVPGLPANGKMHSTVDCNGVVSLVGGP 660
Chlorocebus FEDSESRRDSLFVPHRHGERRNSNVSQASMSSRMVPGLPANGKMHSTVDCNGVVSLVGGP 660
Macaca FEDSESRRDSLFVPHRHGERRNSNVSQASMSSRMVPGLPANGKMHSTVDCNGVVSLVGGP 660
**************** ***************************************
Sodium channel subtypes highly conserved R1621

**Figure S1. Genetic characterization and evolutionary conservation of the SCN3A-R1621Q variant**

A. Sanger sequencing chromatograms of the proband, unaffected sister, and both parents, showing the mosaic *SCN3A* variant in the proband but not in the other family members. The variant position is highlighted in yellow.

B. Exome sequencing read alignments from the proband showing the presence of both reference (C) and variant (T) alleles at the highlighted position, consistent with mosaicism.

C. Sanger sequencing chromatograms showing the SCN3A-R1621Q variant in the germline case and the corresponding control sequence in the control.

D. Schematic representation of the $Na_v1.3$ channel and multiple sequence alignment across species, demonstrating the evolutionary conservation of the arginine residue affected by the p.R1621Q variant. The conserved residue is highlighted in red.

# A

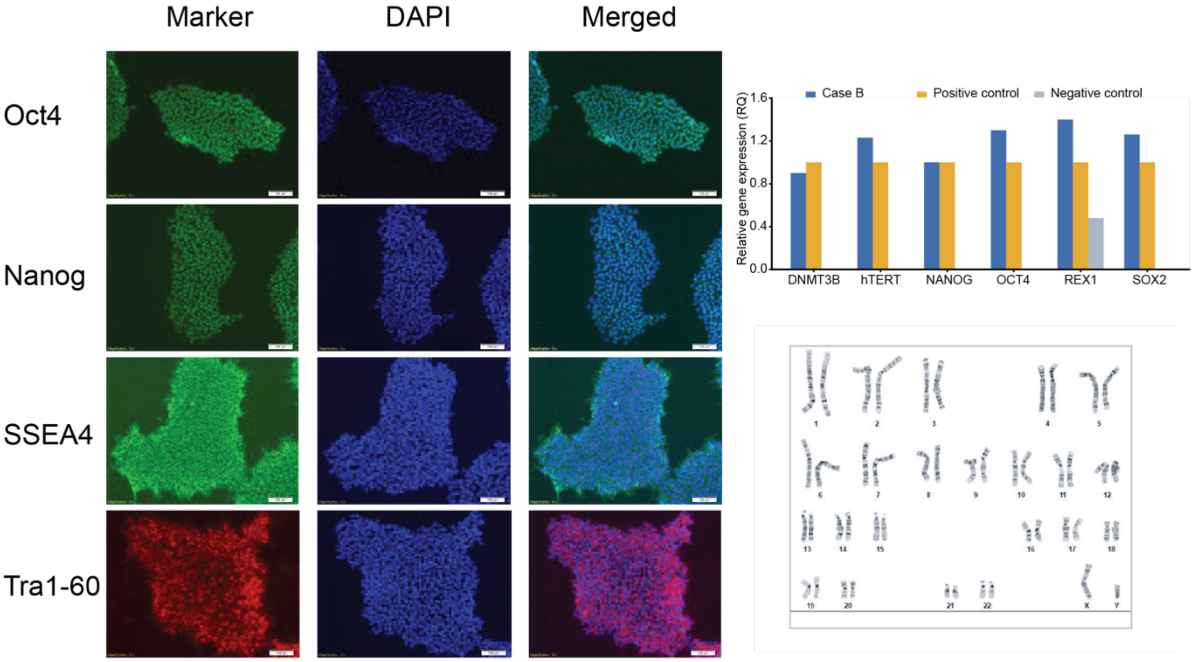

Marker
DAPI
Merged
Oct4
Nanog
SSEA4
Tra1-60
Relative gene expression (RQ)
Case B
Positive control
Negative control
1.6
1.2
0.8
0.4
0.0
DNMT3B
hTERT
NANOG
OCT4
REX1
SOX2
1 2 3 4 5
6 7 8 9 10 11 12
13 14 15 16 17 18
19 20 21 22 X Y


# B

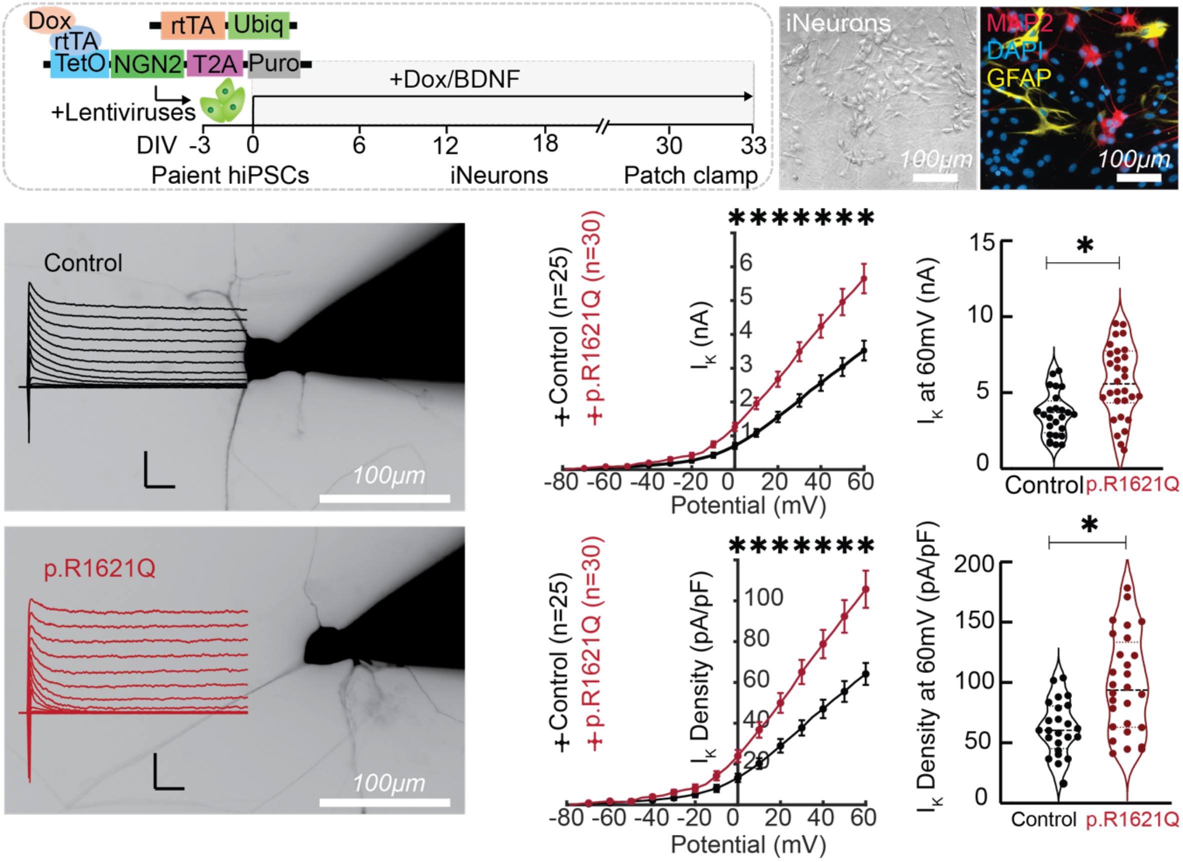

Dox
rtTA
TetO
NGN2
T2A
Puro
rtTA
Ubiq
+Lentiviruses
+Dox/BDNF
DIV -3 0 6 12 18 30 33
Paient hiPSCs
iNeurons
Patch clamp
iNeurons
100μm
MAP2
DAPI
GFAP
100μm
Control
100μm
p.R1621Q
100μm
Control (n=25)
p.R1621Q (n=30)
$I_K$ (nA)
*******
6
5
4
3
2
1
-80 -60 -40 -20 0 20 40 60
Potential (mV)
$I_K$ at 60mV (nA)
*
15
10
5
0
Control
p.R1621Q
Control (n=25)
p.R1621Q (n=30)
$I_K$ Density (pA/pF)
*******
100
80
60
40
20
-80 -60 -40 -20 0 20 40 60
Potential (mV)
$I_K$ Density at 60mV (pA/pF)
*
200
150
100
50
0
Control
p.R1621Q

**Figure S2. SCN3A-p.R1621Q iNeurons exhibit increased outward $K^+$ currents and current density**

A. *Left,* expression of pluripotency markers in case B (scale bars: 100 µm). *Right Top,* qRT-PCR analysis of pluripotency-associated gene expression in patient-derived iPSCs. Relative gene expression levels were normalized to those of the positive control. *Right Bottom,* normal 46XY karyotypes for cell line. No clonal abnormalities detected.

B. *Top Left*, schematic of NGN2 neuronal differentiation of iPSCs from a patient with the SCN3A-p.R1621Q variant. *Top Right*, representative immunofluorescence images of iPSCs neuronal differentiation (DIV 30) with antibody labeling of neuronal-specific markers, microtubule-associated protein 2, MAP2 (red). DAPI (blue) labels nuclei of neurons as well as rat primary astrocytes in co-culture. GFAP (yellow) labels astrocytes (scale bars: 100 µm). *Bottom Left*, representative epifluorescence images of iNeurons loaded with Alexa-Fluor 488 dye (1 µM) during patch recordings (scale bars: 100 µm). Representative voltage clamp traces evoked by step activation routine from -90 mV to +60 mV at 5 mV increments (scale bars: 2 nA/50 ms). *Bottom Middle*, I-V plots showing SCN3A-p.R1621Q iNeurons (red) have larger outward $K^+$ current and increased current densities compared with the control iNeurons (black). *Bottom Right*, quantification of $K^+$ current (*top*) and current density (*bottom*) at +60 mV, showing significant increases in SCN3A-p.R1621Q iNeurons (red) compared with controls (black, $p < 0.05$).

Data points represent individual cells, with bars representing mean per condition ± SEM. Statistical comparisons between groups were made using Welch’s t-test, $p < 0.05$ were considered significant. See Table S7 for statistics.

**A**

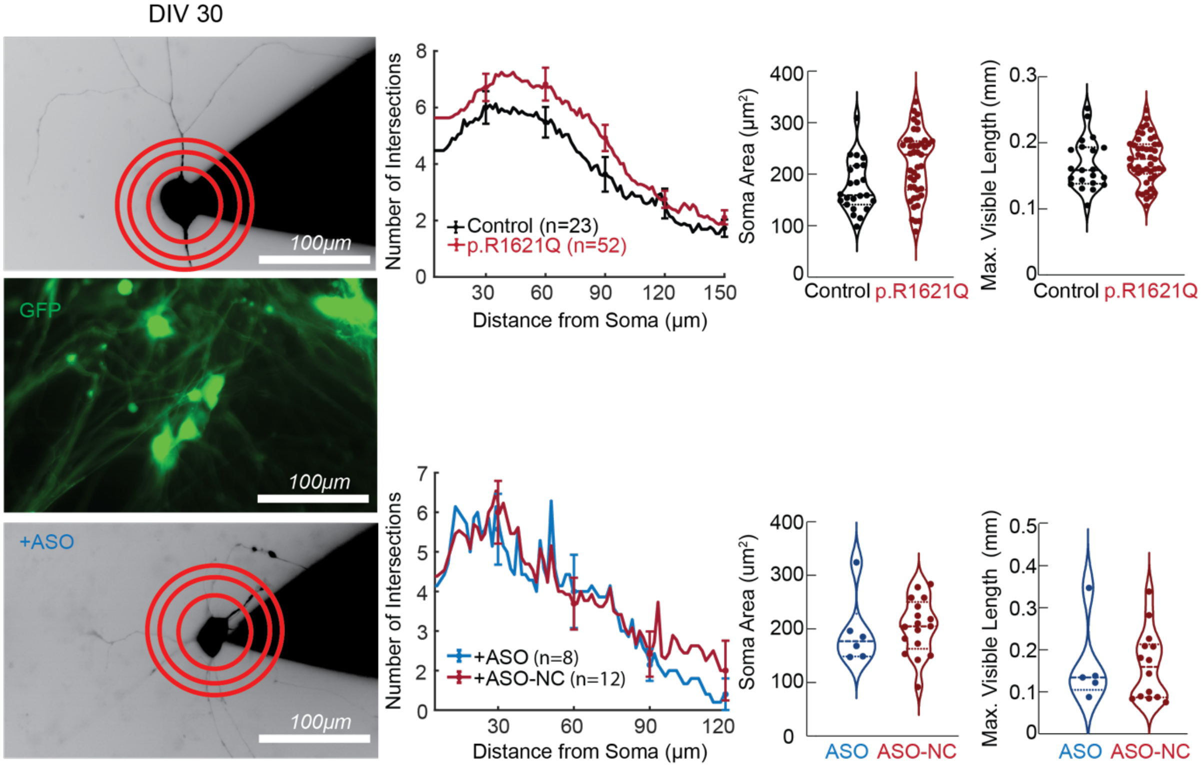


DIV 30
100μm
GFP
100μm
+ASO
100μm
Number of Intersections
8
6
4
2
0
Control (n=23)
p.R1621Q (n=52)
30
60
90
120
150
Distance from Soma (μm)
Soma Area ($μm^2$)
400
300
200
100
0
Control
p.R1621Q
Max. Visible Length (mm)
0.3
0.2
0.1
0
Control
p.R1621Q
Number of Intersections
7
6
5
4
3
2
0
+ASO (n=8)
+ASO-NC (n=12)
30
60
90
120
Distance from Soma (μm)
Soma Area ($um^2$)
400
300
200
100
0
ASO
ASO-NC
Max. Visible Length (mm)
0.5
0.4
0.3
0.2
0.1
0
ASO
ASO-NC


**B**

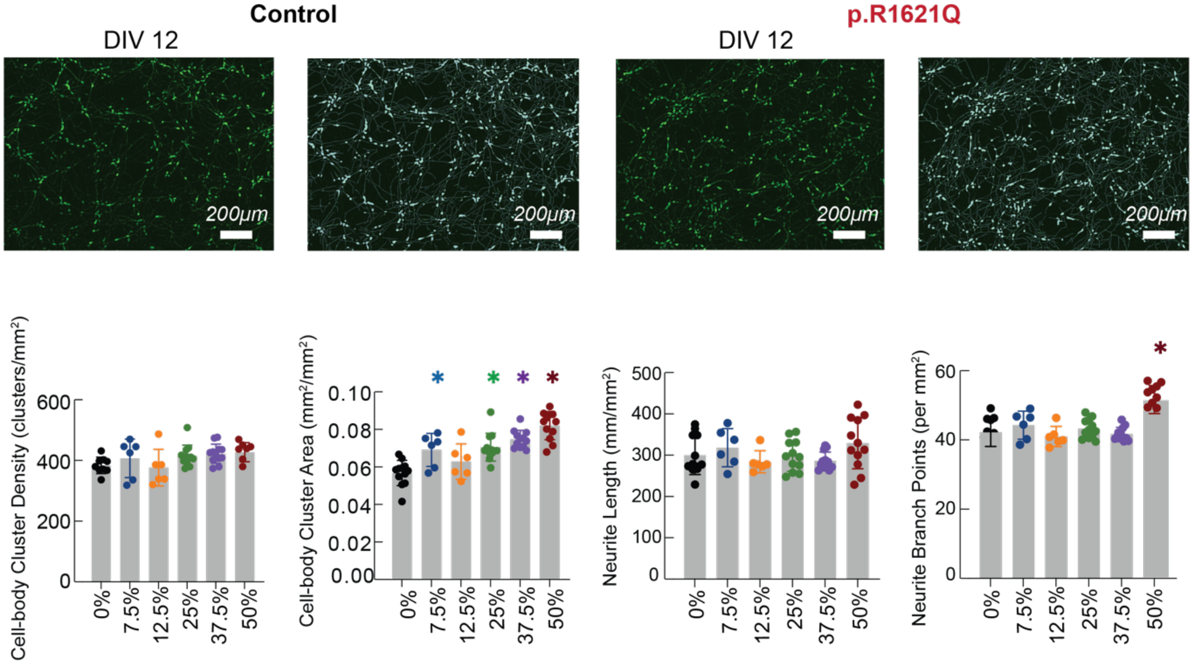


Control
DIV 12
200μm
200μm
p.R1621Q
DIV 12
200μm
200μm
Cell-body Cluster Density (clusters/$mm^2$)
600
400
200
0
0%
7.5%
12.5%
25%
37.5%
50%
Cell-body Cluster Area ($mm^2/mm^2$)
0.10
0.08
0.06
0.04
0.02
0.00
* * * *
0%
7.5%
12.5%
25%
37.5%
50%
Neurite Length ($mm/mm^2$)
500
400
300
200
100
0
0%
7.5%
12.5%
25%
37.5%
50%
Neurite Branch Points (per $mm^2$)
60
40
20
0
*
0%
7.5%
12.5%
25%
37.5%
50%

**Figure S3. SCN3A-p.R1621Q variant has limited effects on iNeuron morphology, with no significant changes following ASO treatment**

A. *Left*, representative epifluorescence images of iNeurons (DIV 30) loaded with Alexa 488 dye (1 µM) with representative Sholl analysis (scale bars: 100 µm). *Top Middle*, quantification of neurite complexity by the number of intersections at increasing distances from the soma in control (black) and SCN3A-p.R1621Q (red) iNeurons. *Bottom Middle*, Sholl analysis of SCN3A-p.R1621Q iNeurons (DIV 30) following 10 days of treatment with ASO- (blue) or ASO-NC- (red). *Top Right*, quantification of soma area and maximum visible neurite length in control (black) and SCN3A-p.R1621Q (red) iNeurons. *Bottom right*, quantification of soma area and maximum visible neurite length in SCN3A-p.R1621Q iNeurons following ASO- (blue) or ASO-NC- (red) treatment. Data points represent individual cells, and summary data are presented as mean ± SEM. Statistical comparisons between groups were performed using Welch’s t-test. $p < 0.05$ was considered statistically significant.

B. *Top*, representative images of GFP-positive iNeurons from control and SCN3A-p.R1621Q iNeurons (DIV 12). *Bottom*, quantitative analysis of morphological properties at early developmental stage (DIV 12) across cultures containing increasing VAFs of SCN3A-p.R1621Q iNeurons (0%, 7.5%, 12.5%, 25%, 37.5%, and 50%). Morphological parameters included cell-body cluster density, cell-body cluster area, neurite length, and neurite branch points. Cell-body cluster area showed a variant-fraction-dependent increase, while most other morphological parameters remained largely comparable across groups, with an increase in neurite branch points observed in the 50% SCN3A-p.R1621Q group. Data are presented as mean ± SEM. Statistical significance was assessed using repeated-measures ANOVA for the effect of genotype ($p < 0.05$).

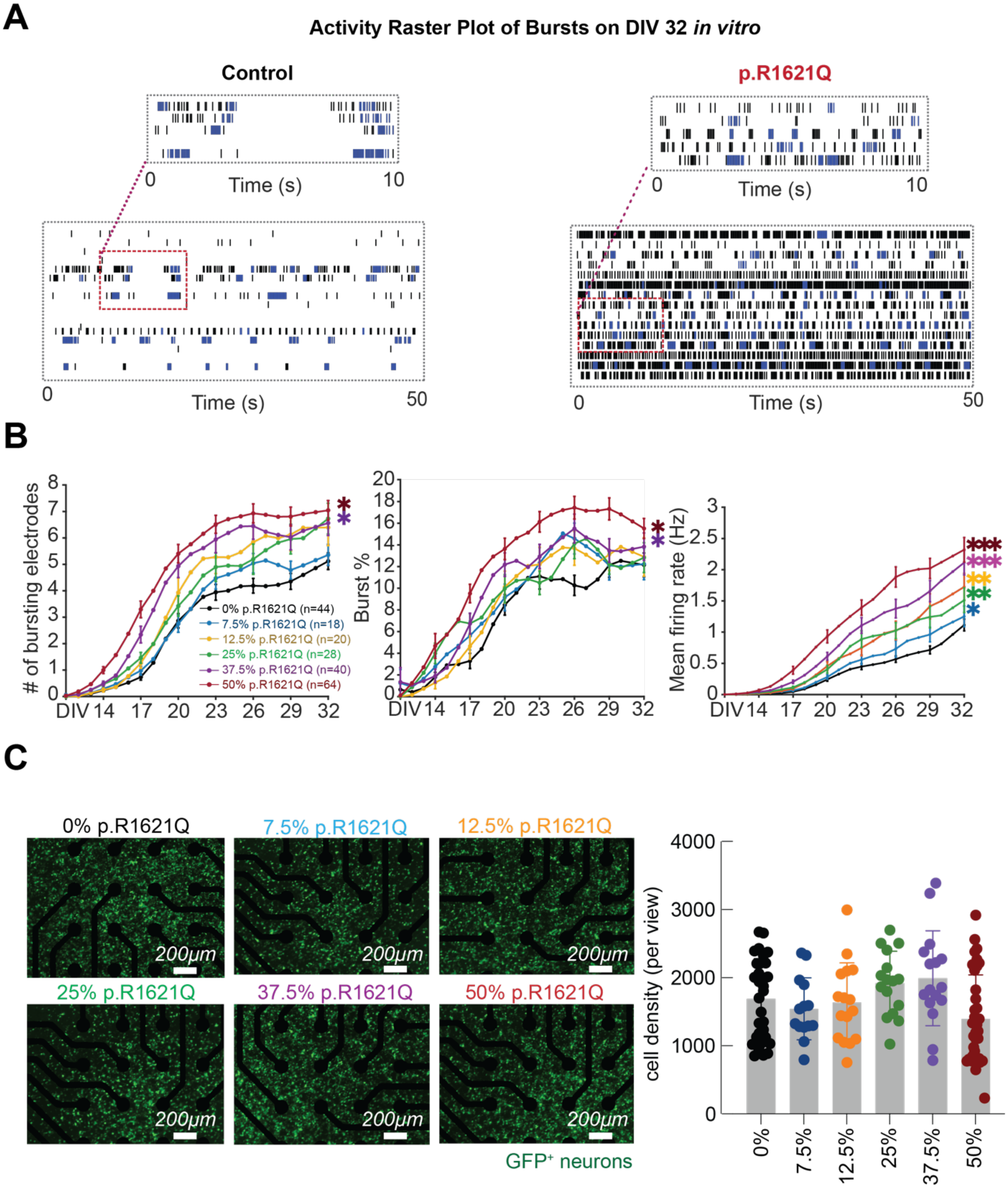

A
Activity Raster Plot of Bursts on DIV 32 in vitro
Control
0
Time (s)
10
0
Time (s)
50
p.R1621Q
0
Time (s)
10
0
Time (s)
50
B
# of bursting electrodes
8
7
6
5
4
3
2
1
0
DIV 14 17 20 23 26 29 32
0% p.R1621Q (n=44)
7.5% p.R1621Q (n=18)
12.5% p.R1621Q (n=20)
25% p.R1621Q (n=28)
37.5% p.R1621Q (n=40)
50% p.R1621Q (n=64)
*
*
Burst %
20
18
16
14
12
10
8
6
4
2
0
DIV 14 17 20 23 26 29 32
*
*
Mean firing rate (Hz)
3
2.5
2
1.5
1
0.5
0
DIV 14 17 20 23 26 29 32
***
***
**
**
*
C
0% p.R1621Q
200μm
7.5% p.R1621Q
200μm
12.5% p.R1621Q
200μm
25% p.R1621Q
200μm
37.5% p.R1621Q
200μm
50% p.R1621Q
200μm
GFP$^{+}$ neurons
cell density (per view)
4000
3000
2000
1000
0
0%
7.5%
12.5%
25%
37.5%
50%

**Figure S4. SCN3A-p.R1621Q variant drives fraction-dependent hyperexcitability**

A. Representative burst-activity raster plots showing spontaneous burst activity across 50 s from control (*left*) and SCN3A-p.R1621Q (*right*) iNeuron at DIV 32. Each row represents one of 16 electrodes, black ticks indicate single spikes, and blue ticks denote spikes occurring within bursts.

B. *Left*, longitudinal analysis of the number of bursting electrodes, burst % (the percentage of total spikes occurring within bursts), and mean firing rate across the 6 groups containing increasing proportions of SCN3A-p.R1621Q iNeurons. Data were collected from 6 independent cortical neurons differentiations. Cultures containing higher proportions of SCN3A-p.R1621Q iNeurons exhibited increased bursting activity, characterized by a greater number of bursting electrodes and higher burst percentages. *Right*, cultures containing higher proportions of SCN3A-p.R1621Q iNeurons exhibited increased spontaneous firing activity, characterized by increased firing rate. Statistical significance was assessed using repeated-measures ANOVA for the effects of variant proportion and variant proportion-by-time interaction. Data are presented as mean ± SEM, with the number of replicate wells (n) indicated in the legend. Statistical significance was assessed using repeated-measures ANOVA for the effect of genotype ($p < 0.05$). Data are presented as mean ± SEM, with the number of replicate wells indicated in each panel.

C. *Left*, representative fluorescence images of iNeurons from the 6 groups containing different proportions of SCN3A-p.R1621Q iNeurons (GFP positive) at DIV 7 following replating onto MEA plates. *Right*, quantification of cell density across the 6 groups, showing no significant differences following replating.

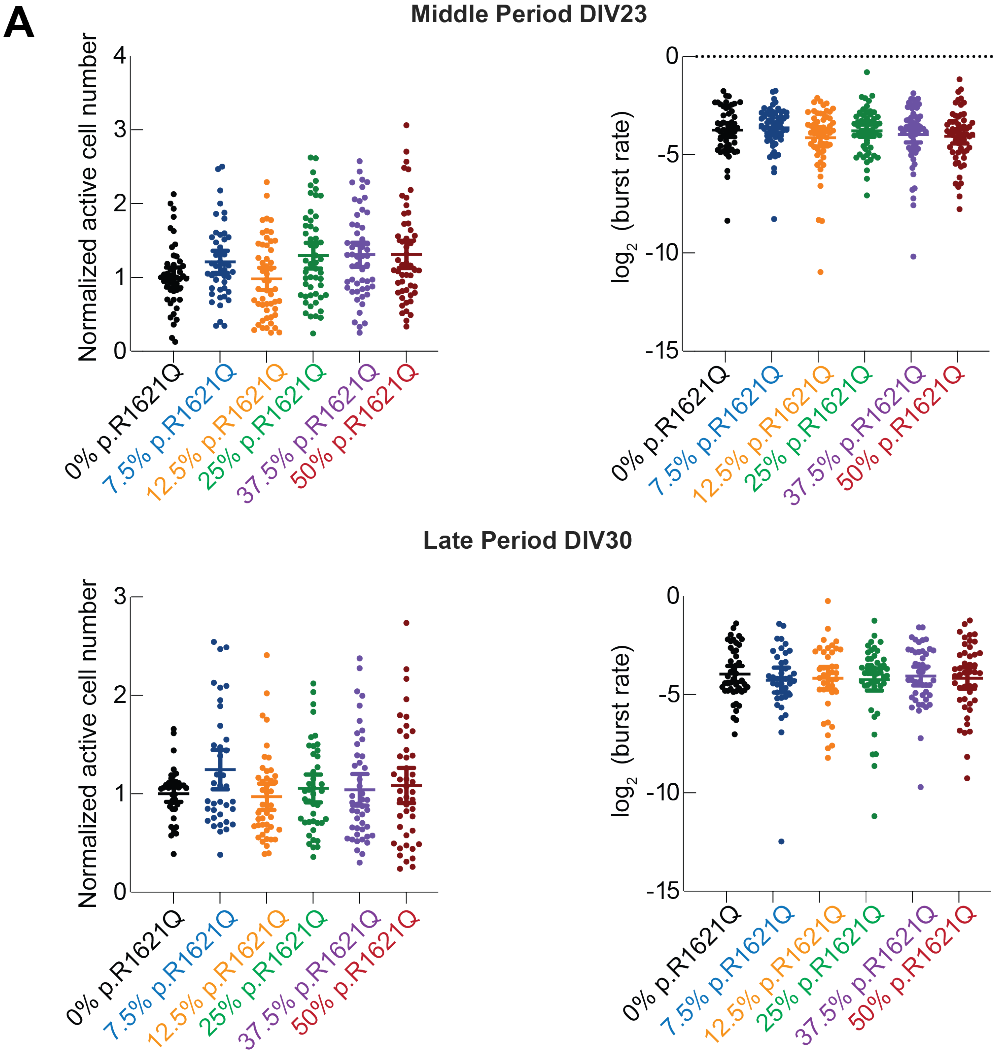

A
Middle Period DIV23
Normalized active cell number
4
3
2
1
0
0% p.R1621Q
7.5% p.R1621Q
12.5% p.R1621Q
25% p.R1621Q
37.5% p.R1621Q
50% p.R1621Q
$log_2$ (burst rate)
0
-5
-10
-15
0% p.R1621Q
7.5% p.R1621Q
12.5% p.R1621Q
25% p.R1621Q
37.5% p.R1621Q
50% p.R1621Q
Late Period DIV30
Normalized active cell number
3
2
1
0
0% p.R1621Q
7.5% p.R1621Q
12.5% p.R1621Q
25% p.R1621Q
37.5% p.R1621Q
50% p.R1621Q
$log_2$ (burst rate)
0
-5
-10
-15
0% p.R1621Q
7.5% p.R1621Q
12.5% p.R1621Q
25% p.R1621Q
37.5% p.R1621Q
50% p.R1621Q

**Figure S5. Active cell numbers and network burst rates remain comparable across SCN3A-p.R1621Q variant fractions**

A. Quantification of $Ca^{2+}$-imaging activity across 6 groups containing increasing VAFs of SCN3A-p.R1621Q iNeurons (0%, 7.5%, 12.5%, 25%, 37.5%, and 50%). Normalized active cell numbers (*left*) and network burst rates (*right*) were quantified separately during the middle (*top*) and late (*bottom*) periods of the recording. Active cell numbers (left) were normalized to the mean active cell count of the 0% control group at each developmental stage. Burst rate is shown on a $log_2$ scale. Each point represents an individual recording/well, and summary data are presented as mean ± SEM.

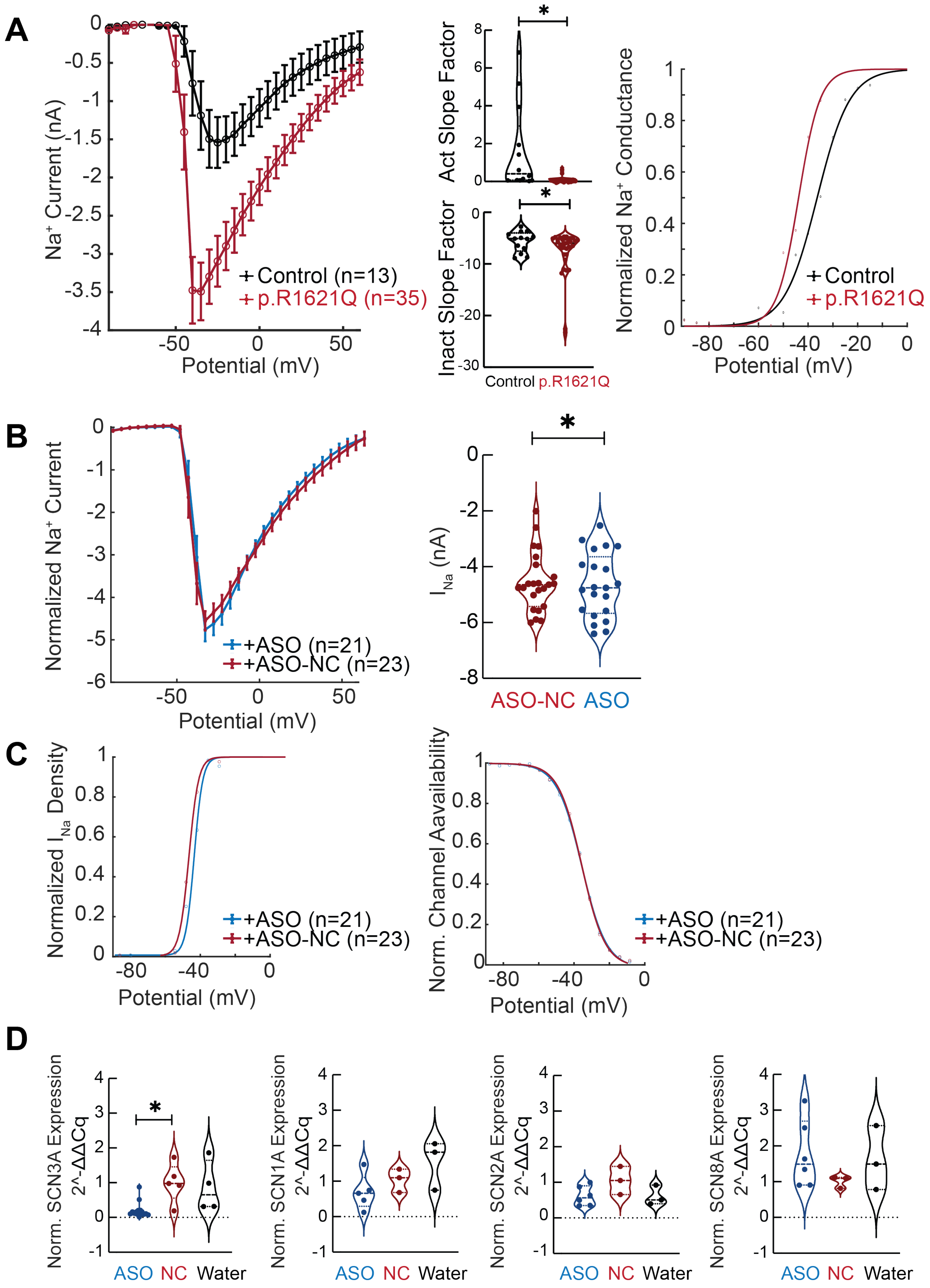

A
Na⁺ Current (nA)
0
-0.5
-1
-1.5
-2
-2.5
-3
-3.5
-4
-50 0 50
Potential (mV)
Control (n=13)
p.R1621Q (n=35)
*
Act Slope Factor
8
6
4
2
0
*
Inact Slope Factor
0
-10
-20
-30
Control p.R1621Q
Normalized Na⁺ Conductance
1
0.8
0.6
0.4
0.2
0
-80 -60 -40 -20 0
Potential (mV)
Control
p.R1621Q
B
Normalized Na⁺ Current
0
-1
-2
-3
-4
-5
-6
-50 0 50
Potential (mV)
+ASO (n=21)
+ASO-NC (n=23)
*
$I_{Na}$ (nA)
0
-2
-4
-6
-8
ASO-NC ASO
C
Normalized $I_{Na}$ Density
1
0.8
0.6
0.4
0.2
0
-80 -40 0
Potential (mV)
+ASO (n=21)
+ASO-NC (n=23)
Norm. Channel Aavailability
1
0.8
0.6
0.4
0.2
0
-80 -40 0
Potential (mV)
+ASO (n=21)
+ASO-NC (n=23)
D
Norm. SCN3A Expression
2^-ΔΔCq
4
3
2
1
0
-1
*
ASO NC Water
Norm. SCN1A Expression
2^-ΔΔCq
4
3
2
1
0
-1
ASO NC Water
Norm. SCN2A Expression
2^-ΔΔCq
4
3
2
1
0
-1
ASO NC Water
Norm. SCN8A Expression
2^-ΔΔCq
4
3
2
1
0
-1
ASO NC Water

**Figure S6. $Na^+$ current properties and the effects of ASO treatment in SCN3A-p.R1621Q iNeurons**

A. *Left*, I-V relationships of peak inward $Na^+$ current in control (black) and SCN3A-p.R1621Q iNeurons (red). *Middle*, Quantification of activation (*top*) and inactivation slope factor (*bottom*) derived from sigmoidal fitting in control (black) and SCN3A-p.R1621Q (red) iNeurons. SCN3A-p.R1621Q iNeurons exhibited a significantly reduced activation slope factor and a more negative inactivation slope factor compared with control iNeurons. *Right*, normalized $Na^+$ conductance-voltage (G-V) curves showing a hyperpolarizing shift in SCN3A-p.R1621Q iNeurons (red) compared with controls (black).

B. *Left*, I-V curves of peak inward $Na^+$ currents in SCN3A-p.R1621Q iNeurons following 10 days of treatment with ASO-(blue) or ASO-NC (red). ASO treatment did not significantly alter peak transient $Na^+$ current compared with ASO-NC treatment, indicating limited rescue of the increased peak $Na^+$ current phenotype. *Right*, quantification of maximum peak $Na^+$ currents in SCN3A-p.R1621Q iNeurons treated with ASO (blue) and ASO-NC (red).

C. *Left*, Boltzmann-fitted voltage-dependent activation curves (left) showing a slight leftward shift in ASO- treated SCN3A-p.R1621Q iNeurons compared with the ASO-NC- treated SCN3A-p.R1621Q iNeurons. *Right*, Boltzmann curves fit to the channel availability showing largely overlapping profiles between ASO- and ASO-NC- treated variant neurons.

Data points represent individual cells, with bars representing mean per condition ± SEM. Statistical comparisons between groups were made using Welch’s t-test; $p < 0.05$ were considered significant. See Table S1 and S2 for statistics.

D. Quantitative qRT-PCR analysis of SCN1A, 2A, 3A and 8A expression following treatment with ASO, ASO-NC, or nuclease-free water control. ASO treatment significantly reduced SCN3A expression relative to the control conditions.

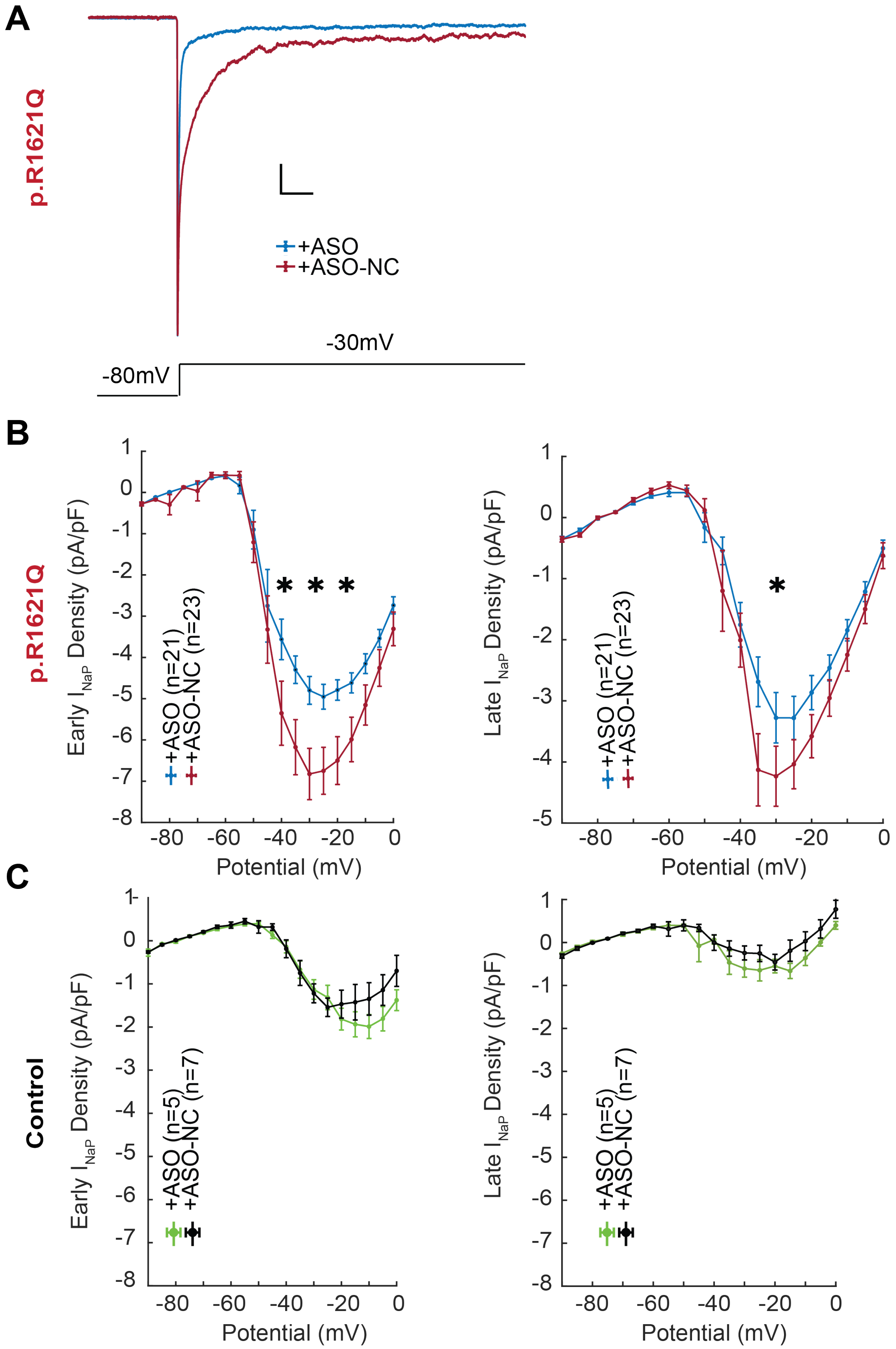

A
p.R1621Q
+ASO
+ASO-NC
-30mV
-80mV
B
p.R1621Q
Early $I_{NaP}$ Density (pA/pF)
1
0
-1
-2
-3
-4
-5
-6
-7
-8
+ASO (n=21)
+ASO-NC (n=23)
* * *
-80 -60 -40 -20 0
Potential (mV)
Late $I_{NaP}$ Density (pA/pF)
1
0
-1
-2
-3
-4
-5
+ASO (n=21)
+ASO-NC (n=23)
*
-80 -60 -40 -20 0
Potential (mV)
C
Control
Early $I_{NaP}$ Density (pA/pF)
1
0
-1
-2
-3
-4
-5
-6
-7
-8
+ASO (n=5)
+ASO-NC (n=7)
-80 -60 -40 -20 0
Potential (mV)
Late $I_{NaP}$ Density (pA/pF)
1
0
-1
-2
-3
-4
-5
-6
-7
-8
+ASO (n=5)
+ASO-NC (n=7)
-80 -60 -40 -20 0
Potential (mV)

**Figure S7. Effects of ASO treatment on persistent $Na^+$ currents in SCN3A-p.R1621Q iNeurons**

A. Representative voltage-clamp traces of persistent $Na^+$ currents recorded from the SCN3A-p.R1621Q iNeurons following 10 days ASO- (blue) and ASO-NC- (red) treatment in response to depolarization to −30 mV from a −80 mV holding potential in vehicle ($K^+$ currents blocked by the Tetraethylammonium chloride, TEA 15 mM and 4-Aminopyridine, 4-AP 1 mM).

B. *Left*, I-V relationships of early persistent $Na^+$ current density measured at 100 ms after the onset of depolarization, showing significantly reduced inward current density in ASO-treated SCN3A-p.R1621Q iNeurons (blue) compared with the ASO-NC-treated neurons (red) at selected membrane potentials. *Right*, I-V relationships of late persistent $Na^+$ current density measured at 500 ms after the onset of depolarization, showing a smaller inward current density in ASO-treated neurons at −30 mV, with largely comparable values at other membrane potentials.

C. I-V relationships of early (*left*) persistent $Na^+$ current density and late (*right*) persistent $Na^+$ current density in control iNeurons treated with ASO (green) and ASO-NC (black). The two treatment groups exhibited largely overlapping I-V relationships.

Data are presented as mean ± SEM. Statistical comparisons between groups were made using Welch’s t-test; $p < 0.05$ were considered significant. See Table S2 for statistics.

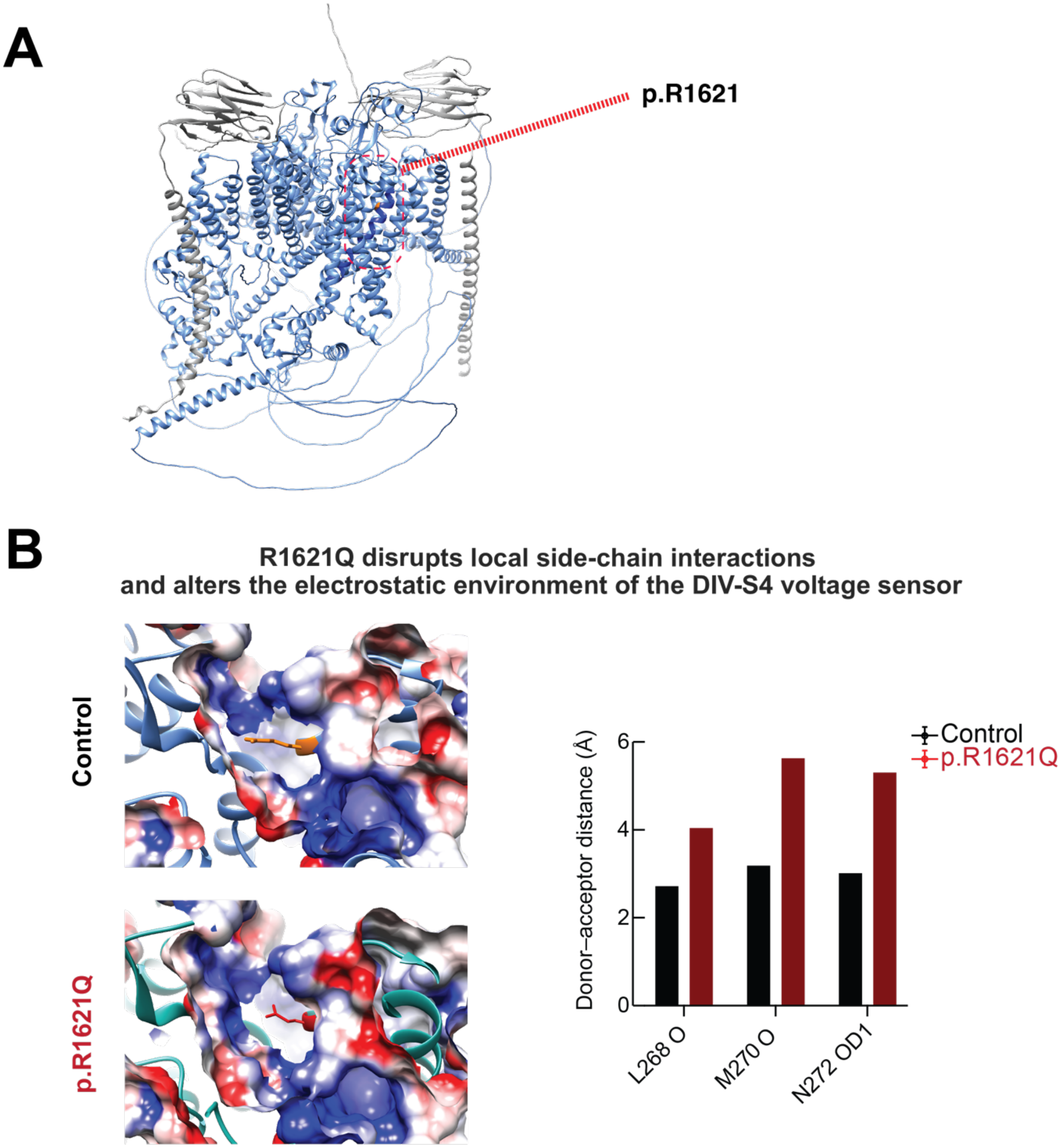

A
p.R1621
B
R1621Q disrupts local side-chain interactions
and alters the electrostatic environment of the DIV-S4 voltage sensor
Control
p.R1621Q
Donor–acceptor distance (Å)
6
4
2
0
L268 O
M270 O
N272 OD1
Control
p.R1621Q

**Figure S8. Structural modeling predicts disruption of local interactions and electrostatics by the variant**

A. AlphaFold-predicted structure of WT SCN3A showing the location of p.R1621 within the DIV-S4 voltage-sensor segment. The SCN3A α-subunit is shown in light blue, with the DIV-S4 segment highlighted in dark blue and p.R1621 highlighted in red. β-subunits are shown in gray.

B. Left panel: Electrostatic surface potential surrounding residue 1621 in the control and p.R1621Q AlphaFold-predicted structures. Electrostatic potentials were calculated using APBS under identical conditions and visualized using the same scale (−5 to +5 kBT/e; red, negative; white, neutral; blue, positive). Replacement of positively charged p.R1621 with neutral p.Q1621 is predicted to reduce and redistribute the local positive electrostatic potential. Right panel: Donor–acceptor distances for the predicted p.R1621-mediated hydrogen-bond network in control and p.R1621Q SCN3A structures. Distances were measured between the p.R1621 side-chain donor atoms (NH1/NH2) or the corresponding p.Q1621 amide donor atom (NE2) and the acceptor atoms of p.L268, p.M270, and p.N272. In the p.R1621Q model, distances were measured between p.Q1621 NE2 and the same acceptor atoms. Together, these structural analyses suggest that p.R1621Q alters the local interaction and electrostatic environment of the DIV-S4 voltage sensor without requiring large-scale local structural rearrangement.

Molecular structures were visualized and figures were generated using UCSF Chimera.

| | Control iNeurons | R1621Q Patient iNeurons | *p*-value |
|---|---|---|---|
| Capacitance (pF) | 45.43 ± 5.6 (13) | 53.74 ± 2.6 (35) | 0.19 |
| Resistance (GΩ) | 1.45 ± 0.2 (13) | 0.94 ± 0.17 (35) | 0.07 |
| Max $I_{Na}$ (pA/pF) | -35.85 ± 4.9 (13) | -63.00 ± 4.6 (35) * | < 0.0001 |
| $V_{1/2}$ for Activation (mV) | -35.91 ± 1.5 (13) | -44.49 ± 0.63 (35) * | 0.0001 |
| Activation Slope Factor (mV) | 1.67 ± 0.6 (13) | 0.15 ± 0.03 (35) * | 0.032 |
| $V_{1/2}$ for Inactivation (mV) | -43.06 ± 0.7 (13) | -44.56 ± 1.1 (35) | 0.26 |
| Inactivation Slope Factor (mV) | -5.87 ± 0.5 (13) | -8.9 ± 1.0 (35) * | 0.012 |
| Early $I_{\text{Persistent current/peak current}}$ (%) at -30mV | 2.59 ± 0.87 (13) | 11.43 ± 1.0 (35) * | < 0.0001 |
| Early $I_{\text{Persistent current/peak current}}$ (%) at -25mV | 1.85 ± 0.4 (13) | 12.45 ± 1.1 (35) * | < 0.0001 |
| Early $I_{\text{Persistent current/peak current}}$ (%) at -20mV | 1.58 ± 0.4 (13) | 13.75 ± 1.1 (35) * | < 0.0001 |
| Early $I_{\text{Persistent current/peak current}}$ (%) at -15mV | 2.90 ± 0.9 (13) | 14.45 ± 1.1 (35) * | < 0.0001 |
| Early $I_{\text{Persistent current/peak current}}$ (%) at -10mV | 4.71 ± 1.0 (13) | 14.30 ± 1.0 (35) * | < 0.0001 |
| Early $I_{\text{Persistent current/peak current}}$ (%) at -5mV | 4.65 ± 1.1 (13) | 13.26 ± 1.0 (35) * | < 0.0001 |
| $I_{\text{Persistent current/peak current}}$ (%) at -30mV | 0.61 ±0.4 (13) | 7.0 ± 0.8 (35) * | < 0.0001 |
| $I_{\text{Persistent current/peak current}}$ (%) at -25mV | 0.23 ± 0.1 (13) | 8.0 ± 0.7 (35) * | < 0.0001 |
| $I_{\text{Persistent current/peak current}}$ (%) at -20mV | 0.65 ± 0.2 (13) | 8.3 ± 0.6 (35) * | < 0.0001 |
| $I_{\text{Persistent current/peak current}}$ (%) at -15mV | 0.74 ± 0.2 (13) | 7.6 ± 0.7 (35) * | < 0.0001 |
| $I_{\text{Persistent current/peak current}}$ (%) at -10mV | 1.3 ± 0.4 (13) | 6.8 ± 0.7 (35) * | < 0.0001 |
| $I_{\text{Persistent current/peak current}}$ (%) at -5mV | 1.4 ± 0.5 (13) | 5.0 ± 0.7 (35) * | < 0.0001 |

Table S1, Electrophysiology values and statistics for control and SCN3A-p.R1621Q iNeurons in voltage clamp, (data corresponds to Figure 2 and S6).

| | + ASO-NC | + ASO | $p$-value |
|---|---|---|---|
| Capacitance (pF) | 58.17 ± 3.0 (23) | 54.52 ± 2.0 (21) | 0.32 |
| Resistance (GΩ) | 0.70 ± 0.08 (23) | 0.78 ± 0.07 (21) | 0.55 |
| Max $I_{Na}$ (pA/pF) | -82.45 ± 5.5 (23) | -87.57 ± 5.5 (21) | 0.51 |
| $V_{1/2}$ for Activation (mV) | -43.68 ± 1.0 (23) | -42.91 ± 0.9 (21) | 0.52 |
| Activation Slope Factor (mV) | 0.16 ± 0.04 (23) | 0.26 ± 0.05 (21) | 0.15 |
| $V_{1/2}$ for Inactivation (mV) | -43.91 ± 0.5 (23) | -44.11 ± 0.6 (21) | 0.79 |
| Inactivation Slope Factor (mV) | -5.57 ± 0.3 (23) | -6.15 ± 0.2 (21) | 0.15 |

Table S2, Summary of voltage clamp kinetics of SCN3A-p.R1621Q iNeurons following 10 days of ASO- or ASO-NC-treatment, (data corresponds to Figure 2 and S6, S7).

| | Control iNeurons | R1621Q Patient iNeurons | *p*-value |
| --- | --- | --- | --- |
| Threshold (mV) | -38.59 ± 1.7 (31) | -50.42 ± 1.6 (55) * | < 0.0001 |
| Latency (ms) | 33.82 ± 1.4 (31) | 33.11 ± 1.5 (55) | 0.72 |
| Rheobase (pA) | 106.52 ± 5.7 (31) | 91.25 ± 5.6 (55) | 0.06 |
| Amplitude (mV) | 66.02 ± 2.9 (31) | 76.26 ± 2.1 (55) * | 0.006 |
| -mAHP (mV) | 37.97 ± 2.1 (31) | 26.15 ± 1.8 (55) * | < 0.0001 |
| Upstroke Slope (V/s) | 24.60 ± 4.1 (31) | 42.17 ± 4.1 (55) * | 0.003 |
| Downstroke Slope (V/s) | -26.59 ± 2.9 (31) | -21.38 ± 1.7 (55) | 0.13 |
| Fullwidth (ms) | 8.75 ± 1.1 (31) | 9.07 ± 0.8 (55) | 0.84 |
| Halfwidth (ms) | 1.82 ± 0.1 (31) | 2.35 ± 0.16 (55) * | 0.009 |
| Max Slope | 137 ± 12 (31) | 174 ± 12 (55) * | 0.03 |
| Min Slope | -42.60 ± 3.4 (31) | -39.86 ± 2.6 (55) | 0.56 |

Table S3, Summary of action potential kinetics of control and SCN3A-p.R1621Q iNeurons, (data corresponds to Figure 3).

| | +ASO-NC | +ASO | *p*-value |
|---|---|---|---|
| Threshold (mV) | -44.03 ± 1.4 (17) | -35.95 ± 0.9 (21) * | < 0.0001 |
| Latency (ms) | 33.11 ± 1.6 (17) | 35.21 ± 1.2 (21) | 0.31 |
| Rheobase (pA) | 96.04 ± 8.7 (17) | 93.21 ± 4.2 (21) | 0.77 |
| Amplitude (mV) | 73.94 ± 2.5 (17) | 66.30 ± 1.7 (21) * | 0.016 |
| -mAHP (mV) | 35.98 ± 2.1 (17) | 45.28 ± 0.9 (21) * | < 0.0001 |
| Fullwidth (ms) | 11.87 ± 0.6 (17) | 6.18 ± 0.5 (21) * | < 0.0001 |
| Halfwidth (ms) | 2.51 ± 0.2 (17) | 2.42 ± 0.1(21) | 0.7 |

Table S4, Summary of action potential kinetics of SCN3A-p.R1621Q iNeurons following 10 days of ASO- or ASO-NC- treatment, (data corresponds to Figure 3).

| | Control iNeurons | R1621Q Patient iNeurons | *p*-value |
| --- | --- | --- | --- |
| Maximum AP Count | 15.04 ± 1.7 (27) | 20.5 ± 1.3 (18) * | 0.014 |
| Run Down Slope | -0.03± 0.004 (27) | -0.003 ± 0.002 (18) * | < 0.0001 |
| Spike Frequency Adaptation | 1.41 ± 0.06 (27) | 1.58 ± 0.11(18) | 0.21 |
| First Threshold (mV) | -36.73 ± 1.7 (27) | -46.16 ± 2.7 (18) * | 0.005 |
| sAHP Area wrt Threshold (V*s) | -21.29 ± 0.7 (27) | -17.89 ± 0.9 (18) * | 0.006 |
| sAHP Area wrt RMP (V*s) | 0.95 ± 0.3 (27) | -0.54 ± 0.4 (18) * | 0.0053 |
| RMP (mV) | -81.67 ± 1.2 (27) | -81.22 ± 2.2 (18) | 0.86 |

Table S5, Summary of spiking kinetics of SCN3A-p.R1621Q iNeurons, (data corresponds to Figure 3).

| | +ASO-NC | +ASO | *p*-value |
| --- | --- | --- | --- |
| Maximum AP Count | 23.08 ± 1.6 (12) | 18.11 ± 1.3 (18) * | 0.02 |
| Run Down Slope | -0.007± 0.003 (12) | -0.006 ± 0.002 (18) | 0.78 |
| Spike Frequency Adaptation | 1.54 ± 0.12 (12) | 1.57 ± 0.21(18) | 0.90 |
| First Threshold (mV) | -41.82 ± 1.2 (12) | -42.11 ± 1.2 (18) | 0.86 |
| sAHP Area wrt Threshold (V*s) | -19.19 ± 1.2 (12) | -21.76 ± 0.7 (18) | 0.076 |
| sAHP Area wrt RMP (V*s) | 0.01 ± 0.5 (12) | -1.9 ± 0.3 (18) * | 0.004 |
| RMP (mV) | -80.60 ± 1.8 (12) | -82.11 ± 0.8 (18) | 0.86 |

Table S6, Summary of spiking kinetics of SCN3A-p.R1621Q iNeurons following 10 days of ASO- or ASO-NC- treatment, (data corresponds to Figure 3).

| | Control iNeurons | R1621Q Patient iNeurons | *p*-value |
|---|---|---|---|
| Capacitance (pF) | 56.65 ± 2.4 (25) | 56.15 ± 3.4 (30) | 0.50 |
| Resistance (GΩ) | 0.63 ± 0.1 (25) | 0.54 ± 0.1 (30) | 0.44 |
| Max Raw $I_K$ (nA) | 3.52 ± 0.3 (25) | 5.65 ± 0.4 (30) * | 0.0001 |
| Max $I_K$ Density (pA/pF) | 64.15 ± 5.4 (25) | 105 ± 9.1 (30) * | 0.0002 |

Table S7, Summary of $K^+$ current properties in control and SCN3A-p.R1621Q iNeurons, (data corresponds to Figure S2).

| **Name** | **Definition** |
| --- | --- |
| mean_firing_rate | Mean firing rate |
| isi_cv | Inter-spike interval coefficient of variation |
| spike_count_fano_factor | Spike-count Fano factor |
| num_of_active_electrodes | Number of active electrodes |
| weighted_mean_firing_rate | Weighted mean firing rate |
| num_of_bursting_electrodes | Number of bursting electrodes |
| mean_burst_duration | Mean burst duration |
| mean_num_of_spikes_per_burst | Mean number of spikes per burst |
| mean_isi_within_bursts | Mean within-burst inter-spike interval |
| median_isi_within_bursts | Median within-burst inter-spike interval |
| median_mean_isi_within_bursts | Median electrode-level mean within-burst inter-spike interval |
| mean_ibi | Mean inter-burst interval |
| mean_burst_rate | Mean burst rate |
| normalized_burst_duration_iqr | Normalized burst-duration interquartile range |
| ibi_cv | Inter-burst interval coefficient of variation |
| burst_pct | Percentage of spikes occurring within bursts |
| normalized_cross_correlation_auc | Normalized cross-correlation area under the curve |
| fwhh_of_normalized_cross_correlation | Full width at half height of the normalized cross-correlation peak |
| synchrony_index | Synchrony index |
| kreuz_spike_distance_synchrony | Kreuz spike-distance synchrony |
| isi_cv_within_bursts | Within-burst inter-spike interval coefficient of variation |
| spike_count_fano_factor_within_bursts | Within-burst spike-count Fano factor |
| mean_isi | Mean inter-spike interval |
| spike_time_tiling_coefficient | Spike-time tiling coefficient |

Table S8, Summary of features used in MEA analysis.

| **Name** | **Definition** |
| --- | --- |
| Burst-rate-per-min | Burst rate (bursts per minute) |
| synchrony_index | Synchrony index (mean event-train correlation) |
| burst_duration_mean_s | Mean burst duration (seconds) |
| burst_amplitude_mean_network_dff | Mean burst peak amplitude |
| recruitment_fraction_mean | Mean burst recruitment fraction |
| auc_per_min_mean | Mean cell positive area under the curve per minute |
| mean_event_auc_dff | Mean event-window positive area under the curve |
| std_amplitude_mean | Mean cell-level standard deviation of event amplitude |
| median_amplitude_mean | Mean cell-level median event amplitude |
| cv_amplitude_mean | Mean cell-level coefficient of variation of event amplitude |
| median_IEI_s_mean | Mean cell-level median inter-event interval (seconds) |
| std_IEI_s_mean | Mean cell-level standard deviation of inter-event interval (seconds) |
| cv_IEI_mean | Mean cell-level coefficient of variation of inter-event interval |
| mean_event_rise_time_s | Mean event rise time (seconds) |
| mean_event_decay_time_s | Mean event decay time (seconds) |
| sync_corr_eigenvalue | Leading eigenvalue of the event-correlation matrix |
| sync_corr_eigenvalue_ratio | Leading event-correlation eigenvalue ratio |

Table S9, Summary of features used in $Ca^{2+}$ imaging analysis.
